# Biallelic *NKTR* variants define a neurodevelopmental spliceosomopathy with craniofacial and brain abnormalities

**DOI:** 10.64898/2026.12.20.26367541

**Authors:** Roberto Oleari, Sofia Marchetta, Federica Amoruso, Martina Orefice, Hilal Aydin, Kexin Xu, Renata Mendes de Freitas, Zeynep Esener, Alyssa J.J. Paganoni, Debora Corsinovi, Alessia Caramello, Stefano Manzini, Thomas Vaccari, Robin Lovell-Badge, Sen Zhao, Sophia Tahir, Khalid Hussain, Fabiola Paolli Monteiro, Mingsheng Ma, Gul Unsel-Bolat, Muhammad Usman Ghani, Hassan Suleman Malik, Ali Hamza Mumtaz, Andrè Pessoa, Nan Wu, Hilmi Bolat, Michela Ori, Anna Cariboni

## Abstract

Neurodevelopmental spliceosomopathies (NDSs) are an emerging class of congenital disorders caused by variants in splicing machinery components, yet underlying genetic and molecular mechanisms are poorly understood. Here, we identify biallelic variants in *NKTR* (*Natural Killer cell Triggering Receptor*) in six individuals with developmental delay, craniofacial dysmorphisms and brain malformations, consistent with an undiagnosed NDS. Although initially described as an immune cell-related protein, we demonstrate that NKTR is a nuclear speckle-associated factor expressed in neural crest-derived craniofacial cartilages in a SOX9-dependent manner. Moreover, *nktr*/*Nktr* loss disrupts craniofacial and brain morphogenesis in zebrafish and perturbs splicing dynamics of genes involved in head development in murine neural crest cells. Our findings establish NKTR as a previously unrecognized regulator of mRNA splicing and expand the spectrum of NDSs, providing new insights into the molecular mechanisms underlying brain and craniofacial development.

## INTRODUCTION

Neurodevelopmental spliceosomopathies (NDSs) are an emerging class of congenital disorders caused by variants in genes encoding components of the spliceosome, the nuclear machinery responsible for pre-mRNA splicing in eukaryotic cells. Affected individuals typically present with developmental delay, intellectual disability, ear and eye anomalies, and variable brain and craniofacial malformations^1–3^. Although spliceosome dysfunction affects a fundamental cellular process shared by virtually all cell types, NDSs exhibit remarkably tissue-specific phenotypes, suggesting that distinct cell lineages differ in their susceptibility to perturbations in RNA processing during embryonic development^4^. Among the developmental structures frequently affected in NDSs are those derived from the neural tube and the neural crest cells (NCCs)^5–8^. NCCs are a transient, multipotent embryonic cell population that emerges at the border of the neural plate and gives rise to a wide variety of cell types and tissues, including peripheral neurons and glia, melanocytes, connective tissues, and much of the craniofacial skeleton^9^. In particular, cranial NCCs give rise to much of the cartilage, bone, and connective tissues of the developing head, including components of the mandible and pharyngeal arches^10–12^. Consistent with the involvement of neural crest-derived structures in these disorders, several NDSs, including Nager syndrome, Guion-Almeida type mandibulofacial dysostosis, cerebro-costo-mandibular syndrome, and Burn-McKeown syndrome are caused by variants in different splicing-related genes and share craniofacial abnormalities accompanied by neurodevelopmental features^13^. These observations suggest that distinct components of the splicing machinery may converge on developmental pathways required for neural and NCC development. However, how splicing regulation intersects with the molecular programs governing these cell populations remains largely unclear.

Pre-mRNA splicing, the process by which introns are removed and exons are joined to generate mature mRNA, is orchestrated by a complex network of proteins that control spliceosome assembly, splice-site recognition and exon selection^4^. Among the factors involved in this process, cyclophilins have emerged as potential regulators of spliceosome function. To date, eight nuclear cyclophilins have been associated with the splicing machinery^14–16^, with pathogenic variants in one member causing a NDS with retinitis pigmentosa^17^. These proteins are characterized by a peptidyl-prolyl cis-trans isomerase (PPIase) domain, which may contribute to the regulation of protein conformational dynamics during spliceosome assembly and function^15,16^. Despite these observations, the molecular mechanisms through which nuclear cyclophilins regulate RNA processing, and their contribution to embryonic development, remain poorly understood.

The *Natural Killer cell Triggering Receptor* (*NKTR*) gene encodes a poorly characterized nuclear cyclophilin, initially identified in the context of natural killer cell-mediated target recognition^18,19^. In addition to the N-terminal PPIase domain, NKTR contains multiple SR-rich regions^14,16,20^, features that further suggest a potential involvement in RNA processing, particularly pre-mRNA splicing. However, whether and how NKTR participates in the splicing machinery, as well as its physiological role during development, remain unknown.

Here, we report biallelic variants in *NKTR* in six individuals from five unrelated families presenting with a previously unrecognized neurodevelopmental disorder, primarily characterized by craniofacial dysmorphism and global developmental delay, with additional brain malformations. To investigate the physiological and disease-related functions of *NKTR*, we combined human genetic findings with cellular, transcriptomic and vertebrate models. Specifically, we identify NKTR as a novel nuclear cyclophilin involved in pre-mRNA splicing, show that its expression is controlled by SOX9, a key transcription factor in cartilage development of the head^21–23^, and establish its essential role for craniofacial and brain development. Collectively, these findings establish *NKTR* deficiency as a cause of a previously unrecognized NDS and highlight the importance of splicing regulation during key developmental programs.

## RESULTS

### Biallelic *NKTR* variants are associated with craniofacial dysmorphism, brain abnormalities and developmental delay in 5 unrelated families

We identified six affected individuals from five unrelated families carrying biallelic variants in the *NKTR* gene (Gene ID: 4820). All individuals presented with an overlapping neurodevelopmental phenotype characterized by developmental delay, craniofacial dysmorphisms and brain abnormalities (**Fig. 1** and **Extended Data Table 1**).

**Figure 1.**
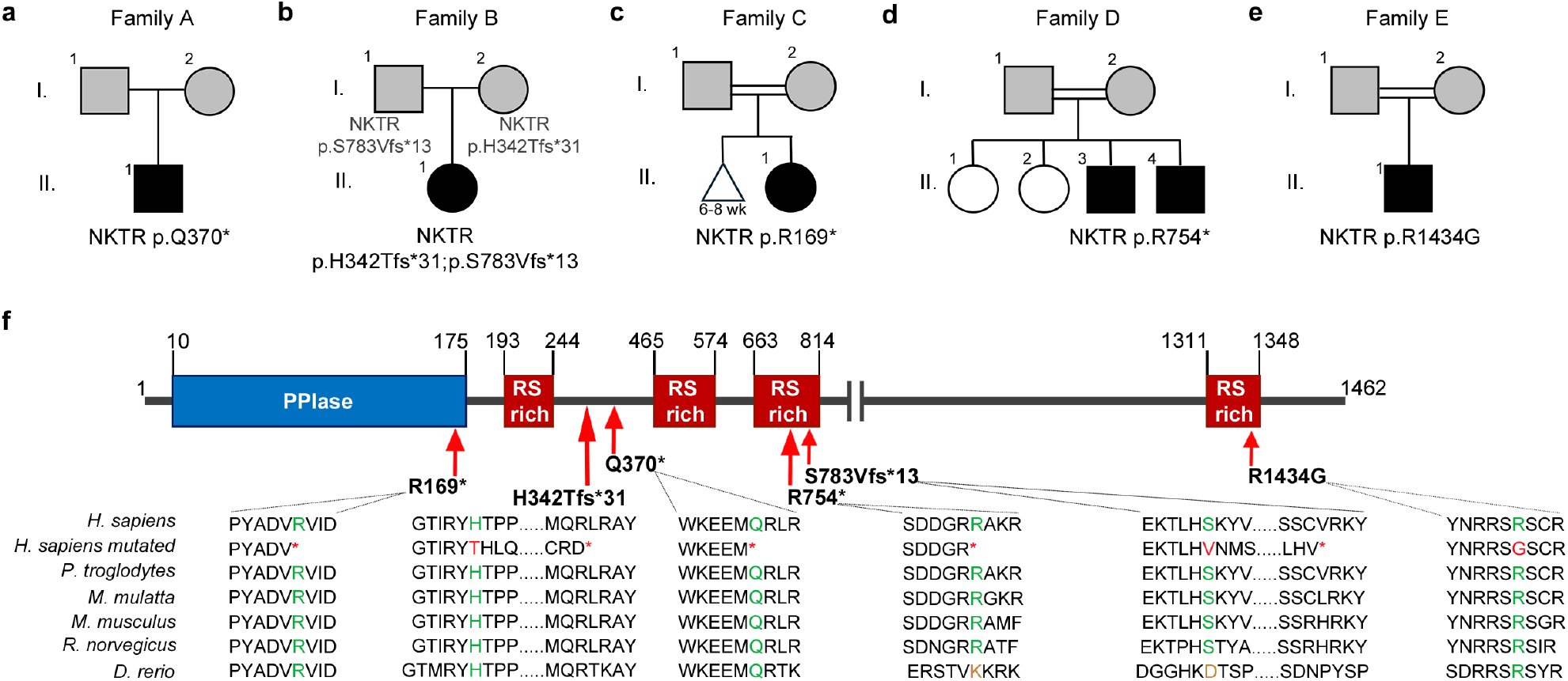
Biallelic variants in *NKTR* cause an autosomal recessive neurodevelopmental disorder with craniofacial defects in six patients from five unrelated families. **a-e.** Pedigrees of the five families reported in this study are shown, with *NKTR* variants given for each proband. Circles, females; squares, males; triangle, spontaneous abortion; unfilled shapes, unaffected; black filled shapes, affected; grey shapes, carriers; double horizontal line, consanguineous marriage. **f.** Structure of human NKTR protein showing peptidyl-prolyl isomerase (PPIase, blue) and arginine-serine rich (RS rich, red) domains. Position of R169*, H342Tfs*31, Q370*, R754*, S783Vfs*13 and R1434G variants within NKTR protein are indicated by red arrows. Partial alignment of protein sequences of vertebrate NKTR orthologue proteins are reported below each variant. Abbreviations: PPIase, peptidyl-prolyl isomerase; RS, arginine-serine.

Patient 1 (Family A) is a male child with global developmental delay, autism spectrum disorder, microcephaly and facial dysmorphic features (**Fig. 1a**). At 0-5 years, bilateral cryptorchidism was surgically corrected and he received intravenous immunoglobulin therapy for hypogammaglobulinemia. At 6-10 years, his weight was 20 kg (−1.12 standard deviation score [SDS]), height 113 cm (−2 SDS), and head circumference 46 cm (−4.26 SDS), indicating severe microcephaly. Examination revealed reduced eye contact, tapering fingers, complex palmar creases, increased interphalangeal and metacarpophalangeal joint laxity, generalized hypertrichosis, and micropenis. Cranial MRI, sleep electroencephalography, and metabolic screening were normal. Ophthalmological examination showed mild bilateral optic disc pallor and suspected retinal dystrophy with “salt-and-pepper” retinopathy. Whole exome sequencing (WES) identified a novel homozygous *NKTR* variant (NM_005385.4: c.1108C>T, NP_005376.2: p.Q370*), confirmed by Sanger sequencing; both parents were heterozygous carriers (**Extended Data Fig. 1a**). Chromosomal microarray and karyotype analyses were normal.

Patient 2 (Family B; **Fig. 1b**) is an female with global developmental delay, intellectual disability, microcephaly, and multiple skeletal abnormalities. Congenital hip and knee dislocations and clubfoot were noted at birth. Progressive microcephaly and craniosynostosis were identified at few months after birth and treated with cranioplasty. Global developmental delay was evident from early childhood. At 11-15 years of age, her weight was 25 kg and height was 133 cm (both -2 to -3 SDS), and her head circumference was 47 cm. Clinical evaluation further revealed dental anomalies, facial dysmorphism, translucent skin, joint laxity, arachnodactyly, and severe kyphoscoliosis. Visual impairment was suspected but could not be confirmed because the patient was unable to complete the examination. Genome sequencing identified compound heterozygous *NKTR* c.1024del (p.H342Tfs*31) and c.2347del (p.S783Vfs*13) inherited from each parent (**Extended Data Fig. 1b**), with no additional disease-causing variants detected in single-nucleotide, copy-number, structural or mitochondrial variants, nor short tandem repeats.

WES of a third individual, a female from an unrelated consanguineous family (Family C), hereafter Patient 3, identified a homozygous nonsense variant in *NKTR* (c.505C>T, p.R169*) located within a 32.9 Mb homozygosity region on chromosome 3 (**Fig. 1d** and **Extended Data Fig. 1c**). A cytomegalovirus infection was detected at 0-5 years and resolved after a six-week course of valganciclovir. She was referred for genetic evaluation because of severe postnatal growth failure, weighing approximately 4.7–4.8 kg (-7.0 SDS) despite adequate dietary intake. At last evaluation, she showed dysmorphic facial features, severe growth failure along with microcephaly (occipitofrontal circumference 36.5 cm, −7.2 SDS). Gross motor development (head control, independent sitting and crawling) was relatively preserved. Electroencephalography showed generalized sharp and slow-wave activity consistent with a generalized seizure disorder. Laboratory investigations also revealed eosinophilia, reduced absolute lymphocyte counts and occult blood in the stool.

Patients 4 and 5 (from Family D) are individuals born to consanguineous parents and presented with global developmental delay, microcephaly and craniofacial dysmorphisms. Patient 4 showed other dysmorphic features, including transverse palmar creases, adducted thumbs and small fingernails, right metatarsus varus and small toe nails. Vision eye tests and renal ultrasound performed at the age of 0-5 year were normal, but the patient was unable to speak and had a general development quotient of 60 in the severely delayed range. At the age of 11-15 years, height velocity was 5.4 cm/year and hearing test showed normal results for both ears. Patient 5 underwent antenatal scans showing dilated large bowel, oligohydramnios and microcephaly. At birth, he presented with an anorectal malformation and colostomy was immediately performed followed by posterior sagittal anorectoplasty and colostomy closure just after birth. Renal and spinal ultrasound performed in the neonatal period showed normal results. Additionally, the patient has short crowded toes with tapered feet and mild syndactyly. Widely spaced dimples over the sacroiliac joints are observed and a hirsute upper back. At 0-5 years old, the patient showed marked hearing loss with bilateral otitis and glue ear as well as severe language and motor delay. Hearing test at the age of 6-10 years old showed normal results for both ears. Upon glucagon stimulation test, he was diagnosed with growth hormone deficiency and at the age of 6-10 years started growth hormone treatment (0.4 mg/day increased to 1.1 mg/day over years). The height velocity improved from 2.5 cm/year prior to hormone replacement therapy to 5.4 cm/year. Patients 4 and 5 carry a nonsense variant in *NKTR* (c.2260C>T, p.R754*), which was discovered by WES and homozygosity mapping, and confirmed by Sanger sequencing; both parents are heterozygous carriers (**Fig. 1d** and **Extended Data Fig. 1d**). Of note, these patients also exhibited a missense variant in *SEMA3G* gene, which we previously linked to GnRH deficiency^24^.

Last, we identified an unrelated male patient (Family E), referred here to Patient 6, harboring a homozygous missense variant in *NKTR* (c.4300A>G, p.R1434G) (**Fig. 1e**). The patient was born from consanguineous parents and was first evaluated few months after birth because of macrocephaly. At last clinical evaluation, he presented with dysmorphic facial features, together with mild global developmental delay.

Notably, through GeneMatcher^25^, we connected with an independent group investigating additional individuals carrying *NKTR* variants and presenting with overlapping clinical features. The clinical and molecular findings from this cohort are reported in a companion study by Wen et al., submitted concurrently to medRxiv, which independently implicates NKTR in both human developmental disorders and the regulation of pre-mRNA splicing.

Human *NKTR* gene maps to chromosome 3p22.1, is composed by 16 exons and encodes a protein of 1462 amino acids, containing at the N-terminal a cyclophilin-like PPIase domain and multiple RS-rich regions (**Fig. 1f**). All the identified variants affect highly conserved residues as shown by ortholog sequence alignments and high GERP++ conservation scores (**Fig. 1f** and **Table 1**); of note, R169* lies in the PPIase domain, while R754* and S783Vfs*13 variants lies in a RS-rich domain. All variants are present in gnomAD only in heterozygous state with an allele frequency <0.0001 (v4.1; accessed on 10/07/2026). 5 out of 6 variants introduce a premature termination codon likely triggering nonsense-mediated mRNA decay (NMD), as predicted by ad hoc in silico tools for truncating variants^26,27^. Together, nonsense variants and single nucleotide deletions are classified as likely pathogenic according to ACMG criteria^28^, whereas the R1434G variant is classified as a variant of uncertain significance (VUS), with supporting evidence for pathogenicity arising from different in silico predictors (**Table 1**).

**Table 1.** Bioinformatic pathogenicity predictions for identified *NKTR* variants. Chr: chromosome; N/A: not available or unknown; NMD: nonsense-mediated mRNA decay; VUS: variant of uncertain significance. NMD score > 0.5 indicate strong mRNA degradation.

| **Patient ID** | **Patient 1** | **Patient 2** | **Patient 3** | **Patient 4-5** | **Patient 6** |
|---|---|---|---|---|---|
| **NKTR variants**<br>NM_005385.4<br>NP_005376.2 | c.1108C>T<br>p.Q370* | c.1024del<br>p.H342Tfs*31;<br>c.2347del<br>p.S783Vfs*13 | c.505C>T<br>p.R169* | c.2260C>T<br>p.R754* | c.4300A>G<br>p.R1434G |
| **Genomic position**<br>GRCh38/hg38 | chr3: 42635311 | chr3: 42635227<br>chr3: 42638051 | chr3: 42631271 | chr3: 42637964 | chr3: 42644002 |
| **gnomAD**<br>v4.1 | 0.00000062 | Absent;<br>absent | 0.0000021<br>(rs1708871551) | 0.00000185<br>(rs1409315492) | 0.00000062<br>(rs2471249833) |
| **GERP++** | 5.86 | 5.68;<br>3.03 | 4.62 | 2.50 | 5.52 |
| **SIFT** | N/A | N/A | N/A | N/A | Deleterious |
| **PolyPhen-2** | N/A | N/A | N/A | N/A | Probably Damaging |
| **Mutation Taster** | Deleterious | Deleterious;<br>Deleterious | Deleterious | Deleterious | Benign |
| **predNMD**<br>v1.0 | NMD, 0.674 | N/A | NMD, 0.679 | NMD, 0.525 | N/A |
| **NMDetectiveB** | NMD, 0.65 | N/A | NMD, 0.65 | NMD, 0.41 | N/A |
| **CADD** | 36 | 34<br>18.2 | 36 | 34 | 33 |
| **ACMG verdict** | Likely pathogenic | Likely pathogenic;<br>Likely pathogenic | Likely pathogenic | Likely pathogenic | VUS |

### NKTR localizes to nuclear speckles and disease-associated NKTR variants disrupt subnuclear targeting

The domain architecture of NKTR is typical of nuclear cyclophilins and SR proteins^14,16,29^. Subcellular localization prediction tools further confirmed enrichment within the nucleus (NucPred; https://nucpred.bioinfo.se/nucpred/)^30^ and, specifically, in nuclear speckles, (SubCell Barcode; https://lehtio-lab.se/subcellbarcode)^31^, membraneless compartments that concentrate splicing factors and highly transcribed pre-mRNAs^32^. In addition, cNLS mapper (http://nls-mapper.iab.keio.ac.jp)^33^ indicated that NKTR contained bipartite nuclear localization signals (NLS) within amino acids 219-241 (ERSRRRKHKRRPKVKRSKKRRKE, cutoff 0.7 and score 8.1), predicting a nuclear localization. Similar predictions were obtained using cNLStradamus (http://www.moseslab.csb.utoronto.ca/NLStradamus)^34^, which also suggested the presence of additional NLSs at positions 426-458, 542-569 and 972-1011 (cutoff 0.7). Last, by integrating different databases of protein-protein interactions, such as STRING (https://string-db.org/; interaction score > 0.4)^35^, IntAct (https://www.ebi.ac.uk/intact/home; MIscore > 0.3)^36^ and BioGRID (https://thebiogrid.org/; number of interactions > 1)^37^, we analyzed NKTR interactome (**Fig. 2a,b** and **Extended Data Fig. 2**). Remarkably, NKTR-interacting proteins common to all databases mainly belong to pathways related to nuclear localization, mRNA processing and spliceosome complex assembly (**Fig. 2c**), further suggesting NKTR requirement in splicing machinery. Altogether, these observations indicate that NKTR may associate with nuclear speckles, where it may contribute to the regulation of mRNA splicing, potentially linking its dysfunction to the pathogenesis of NKTR-associated disease.

**Figure 2.**
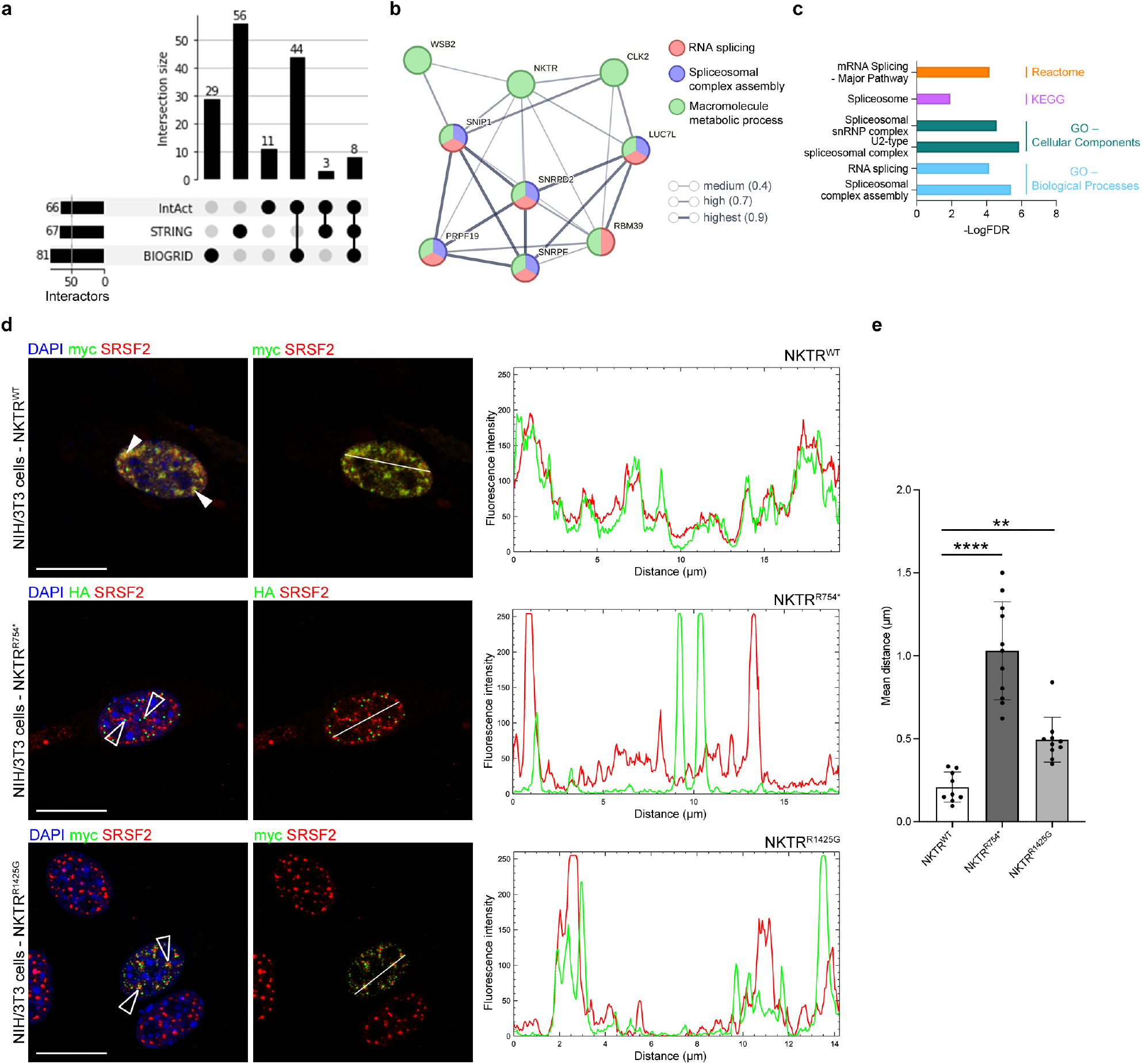
NKTR associates to spliceosome complex and its mutations affect subnuclear localization. **a.** Upset plot showing unique or shared NKTR interactors sourced from three protein-protein interaction databases (STRING, IntAct and BioGRID). **b.** NKTR interactome computed using the STRING database on shared interactors identified in (**a**) applying a medium cut-off score of 0.4. The thickness of each network connection is proportional to the indicated interaction score value. NKTR interactors belong to pathway related to RNA splicing (red), spliceosome complex assembly (blue) and macromolecule metabolic processes (green). **c.** Functional enrichment analysis of NKTR interactors based on Gene Ontology Biological Processes (light blue) or Cellular Components (green), Reactome (orange) and KEGG (purple) annotations. **d.** NIH/3T3 cells transfected with vectors encoding myc- or HA-tagged murine NKTR^WT^, NKTR^R754*^ or NKTR^R1425G^ were immunolabelled for myc/HA (green) and SRSF2 (red). Nuclei were counterstained with DAPI. Solid arrowheads indicate localization of NKTR^WT^ to nuclear speckles, whereas empty arrowheads indicate nuclear localization of mutant NKTR proteins outside nuclear speckles domains. Representative RGB fluorescence intensity profiles corresponding to the white lines shown in the adjacent images are shown on the right. **e.** Quantification of the mean distance between NKTR fluorescence peaks and the nearest SRSF2-positive nuclear speckle along line profiles shown in (**d**) (NKTR^WT^ n = 9; NKTR^R754\*^ n = 11, *P* < 0.0001; NKTR^R1425G^ n = 10, *P* = 0.0091). Abbreviations: FDR, false discovery rate. Data are presented as mean ± SD. \*\**P* < 0.01 and \*\*\*\**P* < 0.0001 after One-way ANOVA followed by Dunnett’s post-hoc test.

Thus, to confirm the subcellular localization of NKTR and assess the functional consequences of the identified variants, we overexpressed myc- or HA-tagged murine orthologues of wild type (WT) and mutated NKTR in NIH/3T3 cells and performed immunocytochemistry. Although in silico predictions indicated that truncating variants likely lead to NMD, these in vitro experiments enabled us to assess the effects of the missense variant, and to investigate the potential residual activity of one representative truncating variant among the four identified, independently of endogenous transcript degradation. Consistent with findings above, NKTR WT localized to the nucleus, where it displayed a punctate pattern characteristic of nuclear speckles, as confirmed by co-expression with nuclear speckle marker SRSF2^32^ (**Fig. 2d**). In contrast, mutant NKTR proteins, while still detectable in the nucleus, failed to fully colocalize with SRSF2-positive speckles, indicating that disease-associated variants impair the proper subnuclear distribution of NKTR, potentially compromising its function within nuclear speckles (**Fig. 2d,e**). Together with the predicted NMD of transcripts carrying truncating variants, these findings support the loss of NKTR function as the underlying pathogenetic mechanism and identify NKTR as a novel nuclear speckle-associated protein implicated in NDSs.

### NKTR is expressed during mouse craniofacial and brain development in neural crest-derived and neural tissues

Given the craniofacial and brain abnormalities observed in patients, we investigated the potential contribution of NKTR to NCC and neural development by characterizing its spatiotemporal expression during mouse embryogenesis. First, we re-analyzed available single-cell RNA-sequencing (scRNA-seq) data from mouse developing craniofacial tissues (56,095 cells) of embryos ranging E10.5-E15.5^38,39^. After clustering based on Uniform Manifold Approximation and Projection (UMAP), we identified mesenchymal (Mes), ectodermal (Ect), cranial neural crest (cNCC), muscle (MC), vascular-endothelial (VEC) and blood cells (BC) (**Fig. 3a**). Cluster identity was confirmed using known marker genes (**Fig. 3b**). Consistent with the ubiquitous expression pattern of spliceosome complex components, *Nktr* is broadly expressed throughout all developmental stages across multiple cell types, including NCCs, mesenchymal, ectodermal, muscle, circulating and endothelial cells (**Fig. 3c**).

**Figure 3.**
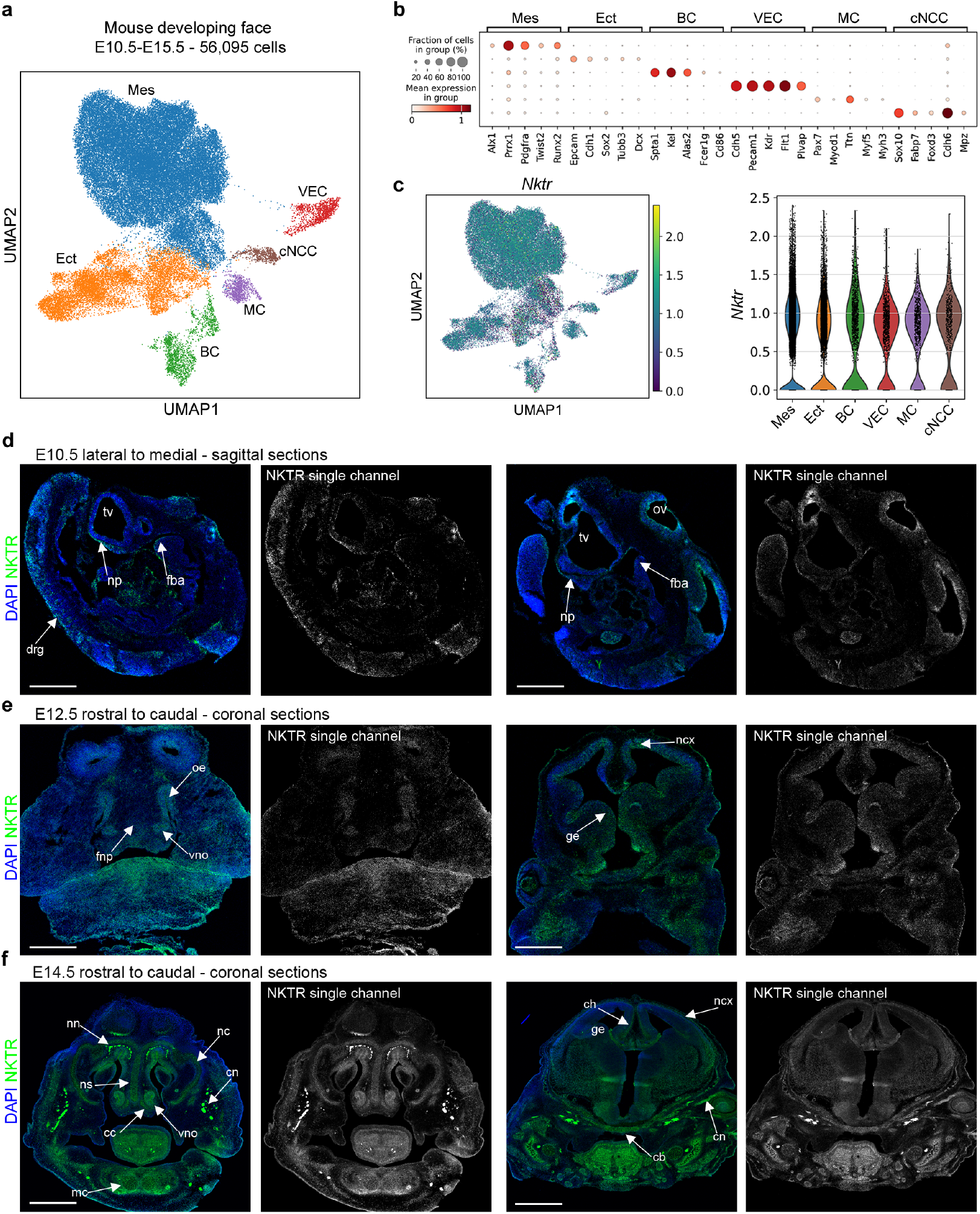
NKTR is widely expressed during mouse embryonic development in craniofacial tissues and brain. **a-c.** scRNA-seq re-analysis of wild type mouse embryo developing craniofacial tissues (E10.5-E15.5) from Craniofacial Multiome Data (doi:10.5281/zenodo.14675171) and GSE205448 datasets. UMAP showing cells sequenced from labelled based on refined cluster annotation (**a**) as indicated by dot plot for marker genes of each cell subpopulation (**b**). UMAP and violin plot showing *Nktr* expression in different cell populations (**c**). Gene expression visualizations were generated from log-transformed normalized counts prior to cell cycle regression and batch correction. **d-f.** Sagittal sections in lateral-medial fashion from wild type mouse embryo heads at E10.5 (**d**) and coronal sections in rostro-caudal fashion from wild type mouse embryo heads at E12.5 (**e**) and E14.5 (**f**) were immunolabeled for NKTR (green). Single channel images are shown beside corresponding panels. White arrows indicate tissues and structures characterized by NKTR expression. Sections were counterstained with DAPI. Abbreviations: UMAP, uniform manifold approximation and projection; VEC, vascular endothelial cells; BC, blood cells; cNCC, cranial neural crest cells; Ect, ectodermal cells; Mes, mesenchyme cells; MC, muscle cells; drg, dorsal root ganglia; np, nasal process; fba, first branchial arch; tv, telencephalic vesicle; ov, otic vesicle; fnp, frontonasal prominence; oe, olfactory epithelium; vno, vomeronasal organ; ge, ganglionic eminence; ncx, neocortex; nn, nasal nerve; nc, nasal caspule; ns, nasal septum; cn, cranial nerve; cc, capsula cartilaginea; mc, Meckel’s cartilage; ch, cortical hem; cb, cranial bone. Scale bars: 200 μm.

To confirm the expression pattern of *Nktr* at protein level, we performed NKTR immunostaining using a commercial anti-NKTR antibody, whose specificity was validated in NIH/3T3 cells overexpressing myc-tagged murine WT NKTR (**Supplementary Fig. 1**). At E10.5, NKTR is expressed in the pre-migratory NCCs at the dorsal neural tube, as well as in the migratory NCCs throughout the rostro-caudal axis, with strong expression observed in the dorsal root ganglia, in the mandibular component of the first branchial arch, in the nasal process as well as in the otic and telencephalic vesicles (**Fig. 3d**). Further, we found NKTR expression at E12.5 and E14.5 in neural crest-derived mesenchymal tissues of the head, including the frontonasal prominence and nasal septum, the nasal capsule, the capsula cartilaginea and Meckel’s cartilages, as well as in neuroectoderm-derived neurogenic epithelia of the nose (olfactory epithelium and vomeronasal organ), in the developing cortex and forebrain (**Fig. 3e,f**); at E14.5, NKTR was also detected on neural crest-derived nasal and cranial nerves (**Fig. 3f**).

To further characterize NKTR expression within the neural crest lineage, we subsequently performed double immunofluorescence staining for NKTR and SOX10, a transcription factor expressed in NCCs and their derivatives^40^. At E10.5, NKTR was detected in SOX10-positive cells within the cranial migratory stream extending from the dorsal neural tube towards the craniofacial region (**Fig. 4a**). At E12.5, when the facial prominences are morphologically distinguishable^41^, NKTR expression was observed in SOX10-positive cells within mesenchymal condensations of the frontonasal prominence, as well as glial cells in the nasal region (**Fig. 4b**). Notably, NKTR displayed a punctate nuclear staining pattern (**Fig. 4a,b)**, consistent with its association with nuclear mRNA processing compartments and our in silico and in vitro findings.

**Figure 4.**
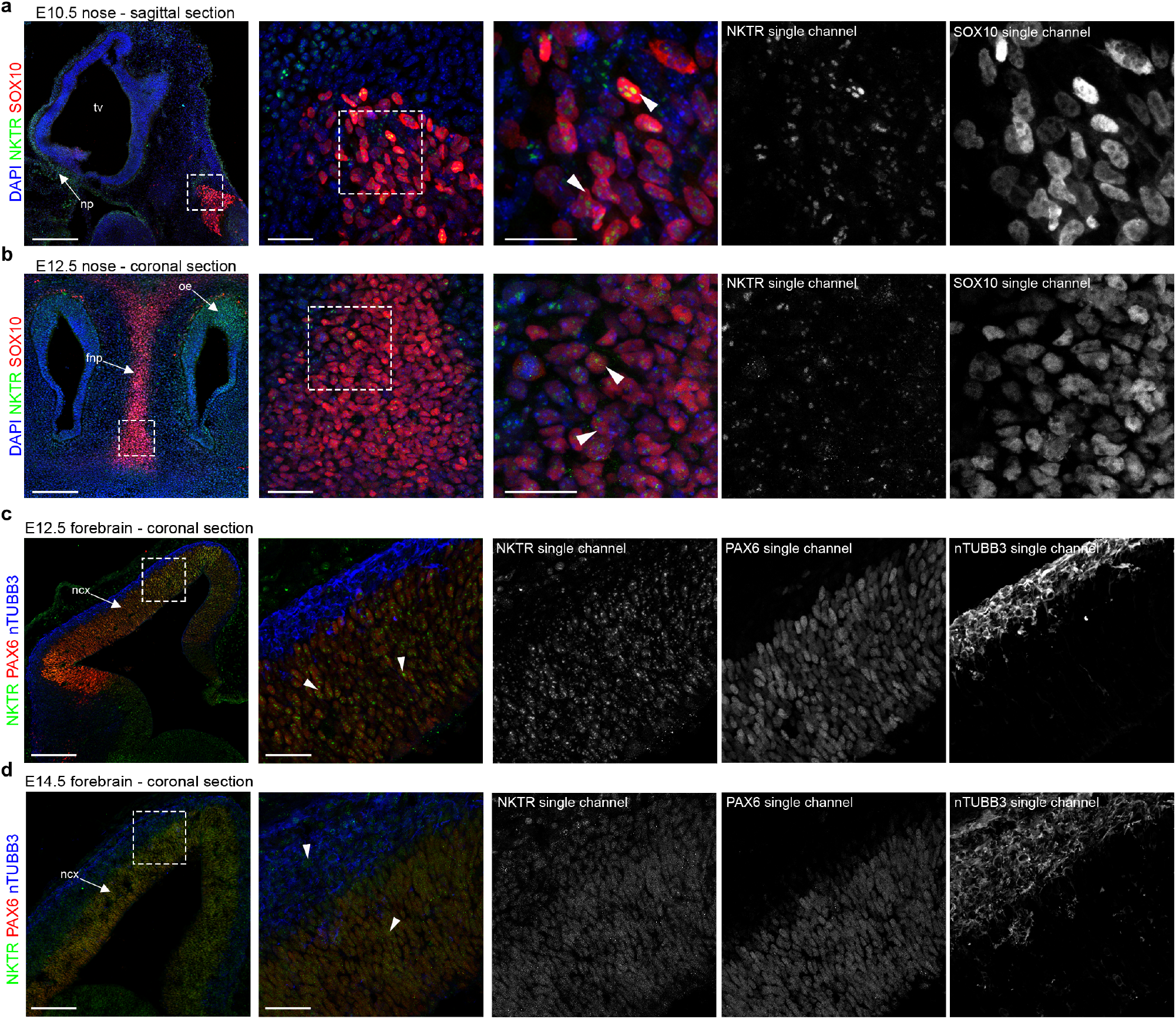
NKTR is expressed by cranial NCC and NCC-derived tissues in mouse developing face. **a.** Sagittal sections from wild type mouse embryo heads at E10.5 at the level of the head were immunolabeled for NKTR (green) and SOX10 (red) to mark NCCs. White arrows indicate tissues and structures characterized by NKTR expression. White arrowheads indicate expression of NKTR in the nucleus of SOX10^+^ cells. Sections were counterstained with DAPI. **b.** Coronal sections from wild type mouse embryo heads at E12.5 at the level of the nose were immunolabeled for NKTR (green) and SOX10 (red) to mark NCCs. White arrows indicate tissues and structures characterized by NKTR expression. White arrowheads indicate expression of NKTR in the nucleus of SOX10^+^ cells. Sections were counterstained with DAPI. **c.** Coronal sections from wild type mouse embryo forebrain at E12.5 at the level of the nose were immunolabeled for NKTR (green), PAX6 (red) and nTUBB3 (blue) to mark cortical neural progenitors and post-mitotic immature neurons, respectively. White arrowheads indicate NKTR expression in the nuclei of PAX6^+^ neural progenitors. **d.** Coronal sections from wild type mouse embryo forebrain at E14.5 at the level of the nose were immunolabeled for NKTR (green), PAX6 (red) and nTUBB3 (blue) to mark post-mitotic immature neurons and mature neurons, respectively. White arrowheads indicate NKTR expression in the nuclei of PAX6^+^ neural progenitors and nTUBB3^+^ post-mitotic neurons. Dotted boxes indicate areas shown at higher magnification next to the corresponding panel. Single channel images are shown beside corresponding panels. Abbreviations: tv, telencephalic vesicle; np, nasal process; fnp, frontonasal prominence; oe, olfactory epithelium, ncx, necortex. Scale bars: 120 μm (**a**, low magnification), 75 μm (**b-d**, low magnification), 15 μm (**a,b**, intermediate magnification; **c,d**, high magnification), 10 μm (**a,b**, high magnification).

Given the broad expression of NKTR in the developing, we further investigated its cellular distribution in the embryonic cerebral cortex by double immunofluorescence staining with markers of distinct neuronal populations. At E12.5, NKTR was predominantly detected in PAX6^+^ neuron progenitors located in the ventricular zone, compared to nTUBB3 post-mitotic immature neurons (**Fig. 4c**). At E14.5, NKTR expression was markedly reduced throughout the developing cortex, without a cell population-specific pattern (**Fig. 4d**). This distribution agrees with published scRNA-seq data of developing mouse brain^42^, showing higher *Nktr* expression in neuron progenitors compared to postmitotic neurons and its decline along with embryonic stage.

NKTR expression supports a potential role for NKTR in early neural crest and brain development, possibly contributing to the craniofacial dysmorphism and microcephaly observed in affected patients.

### NKTR is required for neural crest-derived craniofacial and brain development in zebrafish

To investigate the consequences of *NKTR* loss of function in vivo overcoming the absence of *Nktr* knockout mouse models, we employed the zebrafish *Danio rerio*, a well-established vertebrate model for studying craniofacial and brain development^43–45^. Importantly, zebrafish possess a single orthologue of human *NKTR*, *nktr*, providing a suitable model to investigate its developmental function. We first assessed whether zebrafish *nktr* expression mirrored that in mouse. qPCR on WT embryos at different developmental stages revealed maternal *nktr* expression, followed by a decline at 24 hours post fertilization (hpf) and relatively stable expression levels from 48 hpf onwards (**Fig. 5a**). Whole-mount in situ hybridization (WISH) using a specific antisense riboprobe further revealed *nktr* expression in the developing head between 24 hpf and 5 days post fertilization (dpf) in regions associated with craniofacial cartilage and brain development (**Extended Data Fig. 3a**). Consistently, a published scRNA-seq dataset confirmed the widespread distribution of *nktr* mRNA during zebrafish embryogenesis, with higher transcript abundance in primordial germ cells and endodermal derivatives. Within the nervous system, *nktr* is widely expressed in neuronal progenitors and differentiated neurons, as well as in pre-migratory and migratory NCCs^46^.

**Figure 5.**
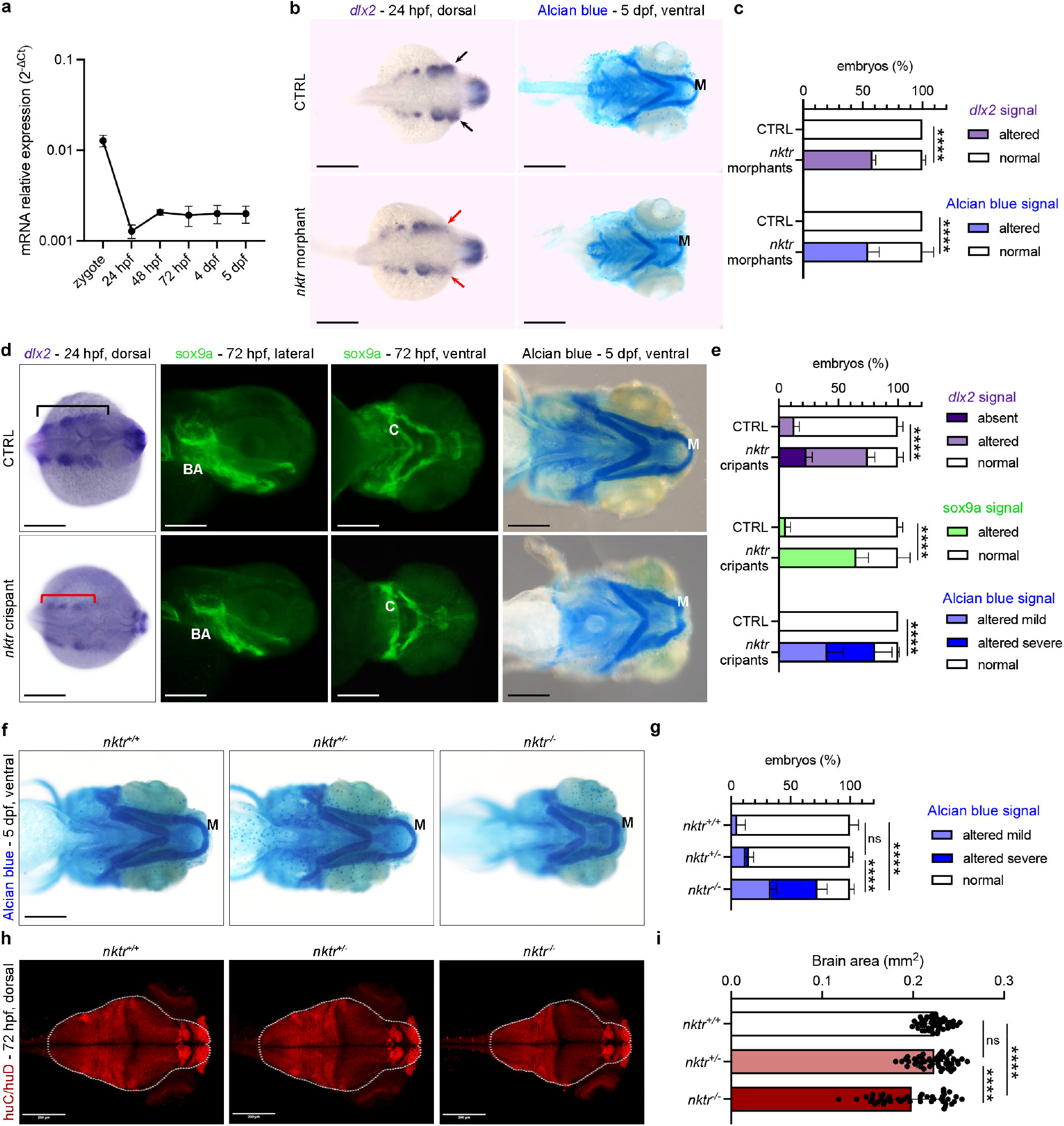
*nktr* loss-of-function in *Danio rerio* alters craniofacial and brain development. **a.** qPCR profile of *nktr* expression at different developmental stages of wild type embryos (n = 3 independent experiments). Cq values are normalized to *eif1a* gene expression. **b.** *nktr* morphant analysis. Left: WISH analysis of *dlx2* expression at 24 hpf. Dorsal view of *nktr*-MO and ctrl-MO embryos hybridized for *dlx2*. Black arrows indicate the normal gene expression pattern; red arrows indicate *dlx2* downregulation. Right: Alcian Blue staining analysis at 5 dpf. Ventral view showed craniofacial cartilage defects in *nktr*-MO when compared to ctrl-MO embryos. **c.** Quantification of *nktr* morphant and control embryos showing altered *dlx2* signal (CTRL n = 80, *nktr* morphants n = 83; *P* = 1.98 × 10^-19^) and Alcian Blue (CTRL n = 108, *nktr* morphants n = 105; *P* = 1.99 × 10^-23^). **d.** *nktr* Cas13 KD analysis. Left: WISH analysis of *dlx2* expression at 24 hpf stage. Dorsal view of *nktr* crispant and CTRL embryos hybridized for *dlx2*. Black brackets indicate the normal gene expression pattern; red brackets indicate altered expression in *nktr* crispant embryos. Middle: immunofluorescence analysis of sox9a expression at 72 hpf. Lateral and ventral view show alterations in craniofacial developing cartilaginous structures in *nktr* crispant embryos. Right: Alcian Blue staining analysis at 5 dpf. Ventral view confirmed cartilage skeletal alteration in *nktr* crispant embryos. **e.** Quantification of *nktr* crispant and control embryos showing altered *dlx2* (CTRL n = 95, *nktr* crispants n = 93; *P* = 2.59 × 10^-18^), sox9a (CTRL n = 88, *nktr* crispants n = 89; *P* = 2.27 × 10^-17^) and Alcian Blue signals (CTRL n = 39, *nktr* crispants n = 36; *P* = 1.64 × 10^-14^). **f.** Alcian blue staining analysis of *nktr^+/+^*, *nktr^+/^*^-^ and *nktr^-/-^* 5 dpf embryos. Ventral view showed craniofacial cartilage defects in *nktr^-/-^* embryos. **g.** Quantification of *nktr^+/+^*, *nktr^+/^*^-^ and *nktr^-/-^* showing altered Alcian Blue signal (*nktr^+/+^* n = 50, *nktr^+/^*^-^ n = 48, *nktr^-/-^* n = 50; *nktr^+/+^* vs *nktr^+/^*^-^: *P* = 0.0883; *nktr^+/+^* vs *nktr^-/-^*: *P* = 4.12 × 10^-13^; *nktr^+/^*^-^ vs *nktr^-/-^*: *P* = 6.59 × 10^-9^). **h.** Immunofluorescence analysis on *nktr^+/+^*, *nktr^+/^*^-^ and *nktr^-/-^* embryos using huC/huD to visualize postmitotic neurons at 72 hpf. Dorsal view shows microcephaly in *nktr^-/-^* embryos. **i.** Quantification of brain area measured using Fiji software of *nktr^+/+^*, *nktr^+/^*^-^ and *nktr^-/-^* (*nktr^+/+^* n = 45, *nktr^+/^*^-^ n = 46, *nktr^-/-^* n = 45; *nktr^+/+^* vs *nktr^+/^*^-^: *P* = 0.9999; *nktr^+/+^* vs *nktr^-/-^*: *P* = 1.25 × 10^-5^; *nktr^+/^*^-^ vs *nktr^-/-^*: *P* = 1.18 × 10^-5^). Abbreviations: M, Meckel’s cartilage; BA, branchial arches; C, Ceratohyal. Scale bars: 300 μm (**b**,**d** left panels), 250 μm (**b**, right panels), 200 μm (**d,** middle panels; **h**), 150 μm (**f**), 125 μm (**d**, right panels). Data are expressed as mean± SD. ns, not significant and **** *P* < 0.0001 after Fisher’s exact test (**c,e**) or One-way ANOVA followed by Tukey’s post-hoc test (**g,i**).

We next examined the contribution of *nktr* to craniofacial and brain development through acute knockdown (KD), using translation-blocking morpholinos (ATG-MOs). To independently validate the resulting phenotypes, we also established a CRISPR/Cas13-mediated transcript KD strategy^47^ targeting *nktr*. This approach enables tunable transcript depletion, with KD efficiency and specificity directly assessed by qPCR (**Extended Data Fig. 3b**). Craniofacial phenotypes in both morphants and Cas13 KD embryos were assessed by Alcian Blue staining and morphometric analyses, respectively. Both approaches resulted in severe craniofacial cartilage defects, including marked hypoplasia of Meckel’s and palatoquadrate cartilages (**Fig. 5b-e**). Since craniofacial cartilaginous structures derive from NCCs that migrate from the neural tube and subsequently differentiate within branchial arches^48^, we next investigated the impact of *nktr* loss-of-function on NCC development. Analysis of *dlx2*-expressing cells revealed defects affecting NCCs from early, pre-migratory stages onwards (**Fig. 5b-e**). Furthermore, sox9a immunofluorescence in *nktr* cripants revealed altered organization of post-migratory NCC within the first and second branchial arches, further supporting a role of *nktr* in the early phases of craniofacial skeletal development (**Fig. 5d)**. Last, to genetically validate the requirement for *nktr*, we analyzed the *nktr^sa^*^37872^ mutant line, which carries a truncating mutation, resembling the nonsense variants identified in Patients 1-5. The presence of this premature stop codon triggered NMD in biallelic *nktr* mutant embryos (**Extended Data Fig. 3c**), thereby supporting the same molecular mechanism in patients, as anticipated by in silico predictions. Morphometric analyses and Alcian Blue staining revealed craniofacial malformations and microcephaly in homozygous mutants. These defects closely phenocopied those observed in *nktr* morphants and Cas13 KD embryos, strikingly recapitulating the clinical features presented by the five patients harboring truncating variants (**Fig. 5f-i**). Collectively, these findings support a conserved role for *NKTR/nktr* in craniofacial and brain development.

### NKTR expression is regulated by SOX9 in NCCs

The conserved expression of NKTR in neural crest-derived craniofacial tissues, together with the craniofacial defects resulting from *nktr* loss-of-function in zebrafish, prompted us to investigate whether *NKTR* is regulated by SOX9, a key transcriptional regulator of chondrogenic specification and differentiation in cranial NCC-derived mesenchyme^21,49,50^.

We first examined the spatial relationship between NKTR and SOX9 expression in the developing mouse face at E14.5, when SOX9 remains strongly expressed in developing craniofacial chondrogenic tissues^22^. Immunostaining on adjacent sections of frontonasal region from E14.5 mouse embryos showed that NKTR is expressed in the SOX9^+^ chondrogenic tissues, such as nasal septum, capsula cartilaginea, nasal capsule as well as in the Meckel’s cartilage (**Fig. 6a**). *Nktr* fluorescent ISH combined with SOX9 immunostaining further confirmed *Nktr* mRNA co-expression in SOX9^+^ cells in cartilage primordia of the nose and the mandible (**Fig. 6b**).

**Figure 6.**
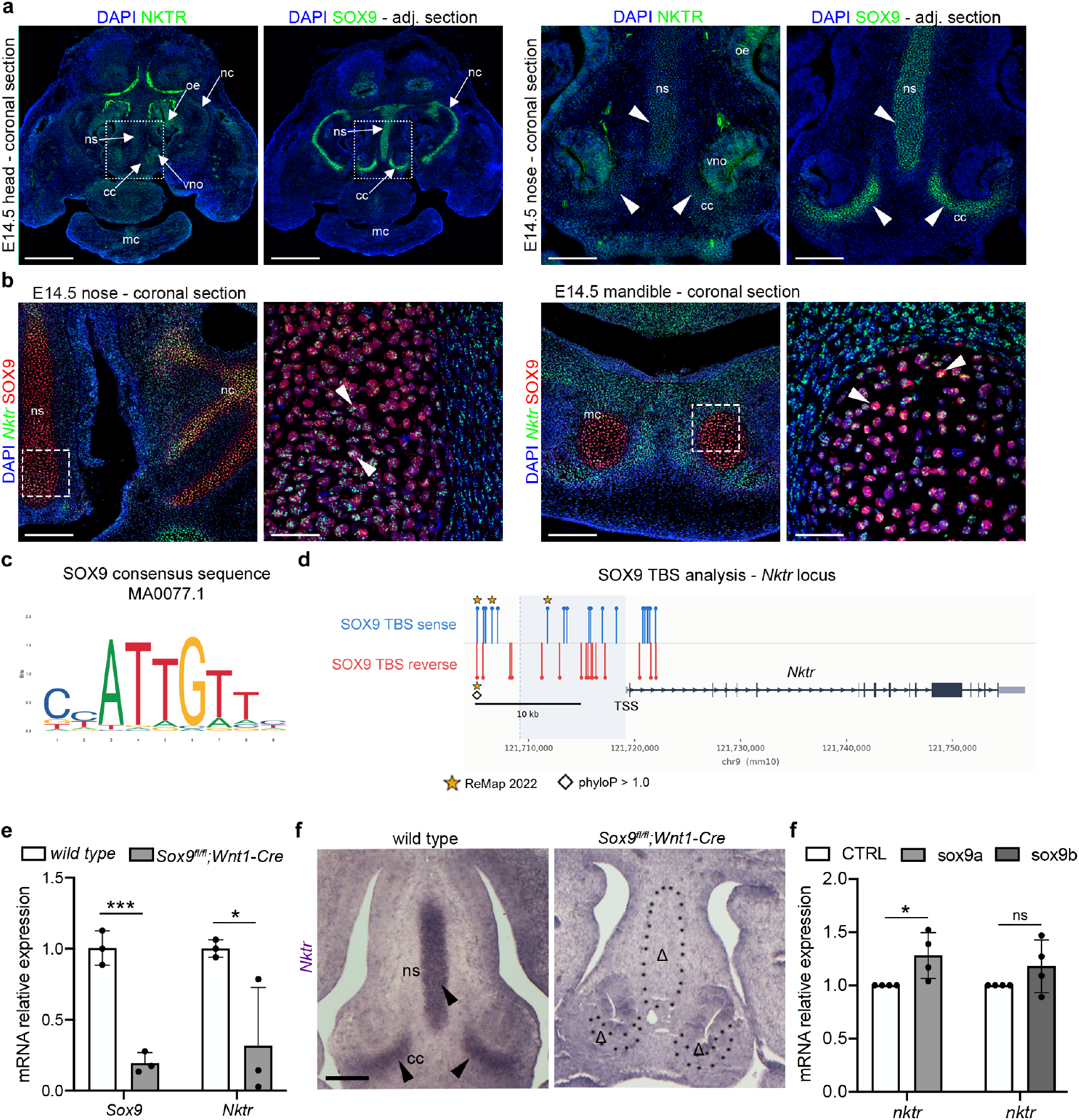
NKTR expression is regulated by SOX9 in chondrogenic tissues of the head. **a.** Adjacent coronal sections from wild type mouse embryo heads at E14.5 at the level of the nose were immunolabeled for NKTR and SOX9 to mark NCC-derived chondrogenic cells. Dotted boxes indicate areas shown at higher magnification on right panels. White arrows point regions of NKTR or SOX9 expression; white arrowheads indicate expression of NKTR in SOX9^+^ chondrogenic tissues of the nose. Sections were counterstained with DAPI. **b.** Coronal sections from wild type mouse embryo heads at E14.5 at the level of the nose (left) and mandible (right) were incubated with *Nktr* specific fluorescent riboprobe (green) and immunolabeled for SOX9 (red) to mark NCC-derived chondrogenic cells. Dotted boxes indicate areas shown at higher magnification on right panels. White arrowheads indicate expression of *Nktr* transcript in the nucleus of SOX9^+^ cells. Sections were counterstained with DAPI. **c,d.** Position Weight Matrix (PWM) representing SOX9 binding consensus sequence sourced from Jaspar database (release 2026, matrix ID MA077.1) (**c**) and schematic representation of mouse *Nktr* promoter and gene (**d**). The genomic region 10 kb upstream to the TSS is highlighted in light gray; black and gray boxes represent exons of the CDS and UTR respectively. Putative SOX9 binding sites on the sense (blue) and antisense (red) strand are depicted with pins. Black diamonds represent evolutionary conserved SOX9 binding sites (phyloP > 1.0); yellow star represents experimentally validated binding sites retrieved in ReMap2022. **e.** qPCR analysis for *Sox9* (*P* = 0.0006) and *Nktr* (*P* = 0.0459) transcripts in E14.5 nasal tissues from wild type (n = 3) and *Sox9^fl/fl^;Wnt1-Cre* (n = 3) calculated relative to controls using *Gapdh*-normalized Cq threshold values. **f.** Coronal sections from wild type and *Sox9^fl/fl^;Wnt1-Cre;* mouse embryo heads at E14.5 at the level of the nose were incubated with *Nktr* specific riboprobe. Black arrowheads indicate expression of *Nktr* transcript in chondrogenic tissues of the nose in WT embryos; Δ indicate absence of *Nktr* transcript in mutant embryos. Black dotted lines indicate presumptive chondrogenic structures. **g.** qPCR analysis for *nktr* transcript in zebrafish embryos overexpressing *sox9a* (*P* = 0.0408) and *sox9b* (*P* = 0.1967) (n = 4; each replicate represents a pool of 30 embryos) calculated relative to controls using *eif1a*-normalized Cq threshold values. Abbreviations: oe, olfactory epithelium; vomeronasal organ, vno; ns, nasal septum; nc, nasal capsule; cc, capsula cartilaginea; mc; Meckel’s cartilage; TSS, transcription start site. Scale bars: 300 μm (**a**, low magnification), 75 μm (**a**, high magnification and **b**, low magnification), 15 μm (**b**, high magnification), 100 μm (**f**). Data are presented as mean ± SD. ns, not significant, \**P* < 0.05 and \*\*\**P* < 0.001 after two-tailed unpaired Student’s t test.

Then, to explore the potential transcriptional basis of the observed co-expression, we analyzed the 5′ regulatory regions of human *NKTR*, mouse *Nktr* and zebrafish *nktr* and identified multiple putative SOX9 binding sites across the three species (**Fig. 6c,d** and **Extended Data Fig. 4**). Integration of motif analysis with ReMap2022 ChIP-seq datasets^51^ and phyloP conservation scores further highlighted the presence of experimentally supported and evolutionarily conserved SOX9-binding regions within the mouse and human promoters, suggesting their potential functional relevance (**Fig. 6d** and **Extended Data Fig. 4a**). Equivalent datasets were not available for zebrafish.

Thus, to confirm whether SOX9 regulates *Nktr*, we analyzed *Nktr* levels in conditional *Sox9^fl/fl^*;*Wnt1-Cre* embryos, in which SOX9 is selectively ablated in neural crest-derived tissues^22^. qPCR analysis of nasal tissues from mutant and WT embryos showed a significant decrease in *Nktr* transcript levels; efficient *Sox9* deletion in mutant embryos was also confirmed by the significant reduction in transcript levels (**Fig. 6e**). In agreement, ISH revealed a marked reduction of *Nktr* expression in NCC-derived structures of the frontonasal region, including the nasal septum and other facial mesenchymal derivatives (**Fig. 6f**). Consistently, qPCR analysis following overexpression of the zebrafish *SOX9* orthologues *sox9a* and *sox9b* showed that *sox9a*, the major regulator of chondrogenesis in zebrafish^52,53^, significantly increased *nktr* expression, whereas *sox9b* had no detectable effect (**Fig. 6g**).

Together, these findings reveal the existence of an evolutionarily conserved SOX9-NKTR regulatory axis acting during craniofacial development.

### NKTR loss impairs alternative splicing in mouse cranial NCCs

Having demonstrated that NKTR localizes to nuclear speckles and is required for normal craniofacial development, we next asked whether NKTR functionally contributes to splicing processes in cranial NCCs. To this end, we used O9-1 cells, an established in vitro model of primary murine cranial NCCs^54^ previously employed to investigate NSD-associated molecular mechanisms^55^. We generated stable *Nktr* KD O9-1 cells by lentiviral delivery of *Nktr*-targeting *shRNA* and performed bulk RNA-seq on *Nktr* KD and scrambled control (*scr*) cells (n = 3 per group). Efficient *Nktr* KD was confirmed by qPCR (**Extended Data Fig. 5a**).

To investigate splicing dynamics in cells depleted of NKTR, we applied replicate multivariate analysis of transcript splicing (rMATS)^56^ and identified 1691 significant differentially splicing events (DSEs), affecting 1293 unique genes, between *Nktr KD* and *scr* cells (false discovery rate (FDR) ≤ 0.05, percent spliced in (|ΔPSI|) ≥ 0.05; **Fig. 7a**). Among DSEs, skipped exon (SE) represented the predominant class of differential events, accounting for approximately 64.93% of all significant changes (**Fig. 7a**), in line with previous observations on splicing programs during mouse craniofacial development^5^. Principal component analysis (PCA) performed on above-threshold PSI values, separately for each class of splicing event, revealed distinct clustering of sample groups according to *Nktr* downregulation, with comparable patterns observed across all splicing categories (**Extended Data Fig. 5b**). Genes undergoing differential splicing mainly belong to pathways related to mRNA processing and splicing as well as head and nervous system development (Gene Ontology Biological Processes, FDR < 0.01; **Fig. 7b**). Moreover, we found a strong significant association among differentially spliced genes and abnormal craniofacial morphology, nervous system development and brain size according to The Mammalian Phenotype Ontology^57^ (FDR < 0.01; **Fig. 7b**).

**Figure 7.**
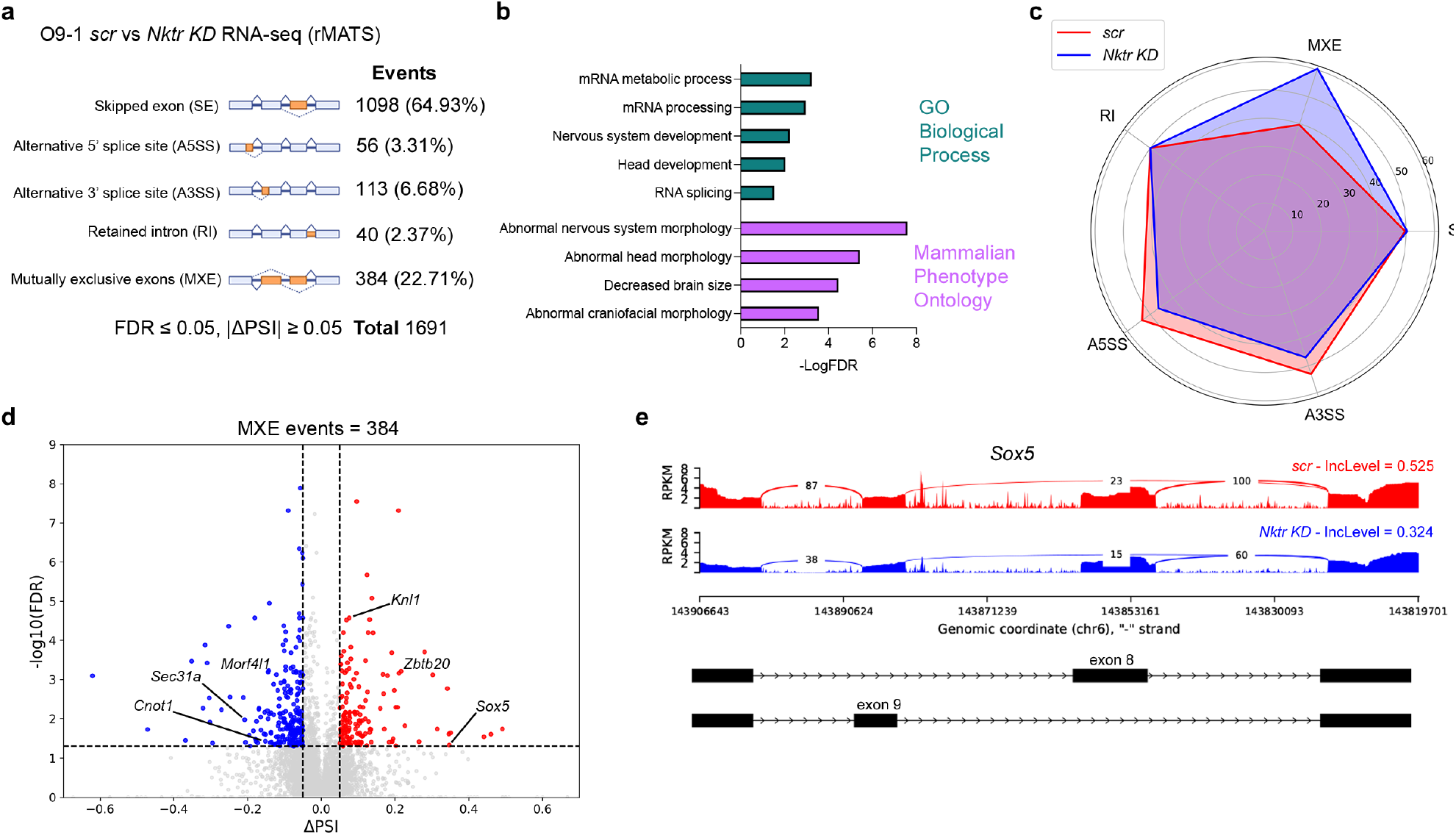
*Nktr* downregulation in murine cranial NCCs leads to aberrant splicing dynamics. **a.** Schematic drawing representing classes of alternative splicing events and summary of DSEs identified by rMATS between *scr* and *Nktr KD* O9-1 cells after filtering for FDR value (≤ 0.05) and |ΔPSI| (≥ 0.05). Created with BioRender. **b.** Functional enrichment analysis of genes affected by DSEs based on Gene Ontology Biological Process (FDR < 0.01) and The Mammalian Phenotype Ontology (FDR < 0.01) annotations. **c.** Radar plot showing percentage of inclusion of splicing events in *scr* and *Nktr-KD* cells for each class of alternative splicing. **d.** Volcano plot showing MXE events. Horizontal and vertical dashed lines mark the threshold of FDR value (≤0.05) and ΔPSI value (≥0.05), respectively. Red and blue dots represent events high in *scr* and *Nktr KD* cells, respectively; grey dots represent not significant events. **e.** Sashimi plots showing examples of MXE events between *scr* and *Nktr KD* cell lines, involving exons 8 and 9 in murine *Sox5*. *scr* and *Nktr KD* cells are represented with red and blue colors, respectively. The black bars and dashed lines at the bottom represent exons and introns, respectively. Density graphs represent reads per kilobase per million (RPKM) mapped to each genomic position. Arcs represent splice junctions; numbers represent counts of reads mapped to splice junctions. Mean PSI values for each condition are shown on top of the sashimi plots.

While DSEs were generally balanced between conditions, mutually exclusive exons (MXE) events showed a marked enrichment in *Nktr KD* cells, suggesting condition-specific regulation of alternative isoform usage (**Fig. 7c**). To explore the underlying pathophysiology, we examined MXE-belonging events affecting known neurodevelopmental-associated genes characterized by craniofacial dysmorphisms and identified 40 such genes (**Fig. 7d** and **Extended Data Table 2**). Among these, *Sox5*, a known transcription factor implicated in the chondrogenic lineage program in concert with *Sox9 and Sox6*^58^, underwent a MXE event (ΔPSI = 0.20, FDR = 0.048), with preferential inclusion of exon 9 in control samples and a shift toward exon 8 usage upon *Nktr* downregulation (**Fig. 7e**).

Together, these findings demonstrate that NKTR regulates alternative splicing programs required for cranial NCC differentiation, providing a mechanistic framework in which SOX9-dependent induction of NKTR couples transcriptional regulation to mRNA processing during craniofacial development.

## DISCUSSION

In this study, we identify biallelic *NKTR* variants in six individuals from five unrelated families presenting with a previously undiagnosed NDS, primarily characterized by craniofacial dysmorphisms, brain abnormalities and global developmental delay. By integrating human genetic findings with cellular analyses, developmental expression studies and complementary functional in vivo and in vitro models, we provide convergent evidence implicating NKTR in craniofacial patterning, with additional findings supporting a contribution to brain development. Our results further link NKTR to RNA processing and identify a regulatory relationship between NKTR and SOX9, a key transcription factor involved in cranial NCC development^59,60^. Together, these findings establish *NKTR* as a novel disease-associated gene and highlight a previously unrecognized connection between developmental transcriptional programs and post-transcriptional gene regulation, expanding the genetic landscape of NDSs.

Although NKTR was initially characterized in the context of natural killer cell function^18,19,61^, its molecular function has remained largely unexplored. Its domain architecture, comprising a PPIase domain and multiple SR-rich regions, typical of cyclophilins and splicing-related SR proteins, respectively^14,16^, prompted us to investigate its potential involvement in mRNA processing. Consistent with this hypothesis, overexpressed NKTR colocalized with SRSF2^+^ nuclear speckles in cultured murine fibroblasts, while interactome analyses identified associations with proteins involved in mRNA processing. These observations are further supported by a recent large-scale human nuclear proteome study identifying NKTR among nuclear spliceosome- and nuclear speckle-related proteins^62^, and by immunoprecipitation-mass spectrometry data reporting interactions between NKTR-SRSF2 splicing complex in human HAP1 cells^63^. Although these findings do not establish a direct role for NKTR in spliceosome function, they provide a rationale for investigating its contribution to mRNA processing. Importantly, *Nktr* KD in O9-1 cells, a model of primary NCCs^54^, resulted in profound splicing alterations, providing functional evidence linking NKTR to mRNA processing in a developmentally relevant cellular context. Nevertheless, further studies are needed to determine whether NKTR contributes directly to mRNA splicing or acts indirectly by modulating other RNA-processing factors.

Given the prominent craniofacial and brain abnormalities observed in affected individuals, and the lack of information on NKTR expression and function during embryonic development, we investigated its expression and functional relevance using complementary in vivo mouse and zebrafish models. NKTR was broadly expressed in developing murine head structures, consistent with the widespread expression of several components of the mRNA splicing machinery during embryogenesis^4^. Its detection in NCC and neural tissues across developmental stages was further strengthened by publicly available scRNA-seq datasets^42,46^, supporting NKTR requirement in both craniofacial and brain development. In agreement, functional analyses in zebrafish provided complementary in vivo evidence for these roles. The convergence of phenotypes upon MO-mediated depletion, Cas13-mediated transcript KD and genetic deletion in a mutant line strongly highlights a conserved role for *nktr* in head cartilage and brain development. Notably, the zebrafish mutant carries a protein-truncating variant analogous to those identified in five of the six affected individuals and recapitulates key features of the human phenotype, including craniofacial abnormalities and microcephaly. Characterization of this mutant line also provided in vivo evidence that the nonsense variant triggers NMD, supporting the proposed molecular consequence of protein-truncating variants in the patient cohort. The absence of overt abnormalities in heterozygous fish is also consistent with a recessive mode of inheritance. Collectively, these findings establish zebrafish as a relevant model for studying NKTR-associated developmental defects in absence of murine *Nktr* null models. They also provide in vivo genetic evidence that biallelic loss of *NKTR* disrupts craniofacial and brain development, linking *NKTR* deficiency to the developmental abnormalities observed in affected individuals.

A key finding of our study is the regulatory relationship between NKTR and SOX9, which provides a potential link between developmental transcriptional programs and mRNA processing. SOX9 is a central regulator of cranial NCC differentiation and chondrogenesis^49,50,58^, and its disruption causes profound abnormalities in skeletal development^22^. We found that *Nktr* expression was reduced following NCC-specific deletion of *Sox9* in mice and increased following overexpression of *sox9a* in zebrafish. The identification of putative SOX9-binding motifs in the promoter regions of human, mouse and zebrafish *NKTR* further supports this relationship. Although predicted binding motifs alone do not demonstrate direct transcriptional regulation, the concordant expression changes across complementary models, together with evidence of SOX9 occupancy at mouse *Nktr* promoter from ReMap database^51^, strengthen the hypothesis that NKTR is regulated by SOX9 during development. This relationship raises the possibility that developmental transcription factors may influence post-transcriptional gene regulation through the control of mRNA processing factors. In this context, NKTR may represent one of the factors linking SOX9 activity to the regulation of alternative splicing programs underlying craniofacial patterning. Consistently, splicing alterations following *Nktr* KD in O9-1 cells affected several genes associated with human disorders characterized by craniofacial dysmorphisms, microcephaly and neurodevelopmental impairment. Further, among DSEs, we detected SOX9-related genes, including *Sox5*, *Med12*, *Fbxw7* and *Zbtb20*^21,64–66^, suggesting that NKTR contributes to the post-transcriptional modulation of a broader SOX9-associated regulatory network involved in craniofacial development. In particular, *SOX5*, member of SOX9-dependent chondrogenic trio^58^, is mutated in Lamb-Shaffer syndrome (OMIM #616803), a neurodevelopmental disorder characterized by global developmental delay, intellectual disability, expressive language impairment and mild facial dysmorphic features^67^. These findings raise the possibility that NKTR-dependent splicing contributes to the post-transcriptional regulation of developmental pathways involving SOX9.

An important question arising from our findings is why NKTR dysfunction predominantly affects craniofacial and brain development despite its potential involvement in broadly used nuclear processes. The coordinated specification, migration and differentiation of cranial NCCs and neural progenitors may render these cell populations particularly sensitive to alterations in mRNA splicing, given their extensive transcriptional and developmental remodeling occurring throughout embryogenesis^3,4,7^. NKTR dysfunction may therefore interfere with developmental programs that depend on precise transcript processing, with differences in transcript isoform usage, the expression of mRNA processing factors and the composition of protein interaction networks potentially contributing to tissue-specific vulnerability. The neurological manifestations observed in affected individuals and zebrafish models, together with NKTR expression in developing neural tissues, further suggest that neuronal lineages may have distinct requirements for NKTR function. Whether craniofacial and neurological manifestations arise from shared molecular defects or reflect distinct, lineage-specific consequences of NKTR dysfunction remains to be determined.

Beyond the core craniofacial and neurodevelopmental features, the clinical presentation of affected individuals points to a potentially broader and variable phenotypic spectrum associated with biallelic *NKTR* variants. Additional manifestations, including skeletal abnormalities such as scoliosis, as well as genital and immune-related findings in some individuals, warrant further investigation. Of note, head circumference differed between individuals according to variant class: all five individuals carrying protein-truncating variants presented with microcephaly, whereas the individual homozygous for the R1434G missense variant presented with macrocephaly. Although this observation raises the possibility that different classes of *NKTR* variants may have distinct phenotypic consequences, the limited number of affected individuals precludes establishing a genotype-phenotype correlation. Yet, both R1434G and the tested truncating variant R754* impaired NKTR localization to nuclear speckles in vitro, as previously shown for variants in other spliceosome components^68^, suggesting that altered subnuclear distribution may represent a shared cellular consequence of different variant classes. Nevertheless, their effects on protein abundance and molecular function may differ: protein-truncating variants are predicted to reduce *NKTR* abundance through NMD, whereas R1434G may preserve protein production while affecting specific molecular functions or interactions. Further functional and clinical studies will be necessary to assess whether these differences contribute to the phenotypic variability observed among affected individuals. Patient-derived induced pluripotent stem cells differentiated into neural crest and neuronal lineages could provide a valuable model to investigate both the lineage-specific consequences of NKTR deficiency and the potential functional differences between variant classes, including their effects on transcript abundance, splicing patterns and developmental programs.

In conclusion, our study identifies biallelic *NKTR* variants as the cause of a previously undiagnosed NDS primarily characterized by craniofacial dysmorphism, developmental delay and variable additional manifestations. By combining human genetic findings with molecular analyses and complementary developmental models, we establish a role for NKTR in vertebrate craniofacial development and provide functional evidence linking NKTR to mRNA splicing. Furthermore, our findings identify a regulatory relationship between SOX9 and NKTR, suggesting a potential mechanism through which developmental transcriptional programs may influence post-transcriptional gene regulation. These results expand the genetic landscape of developmental disorders associated with mRNA processing defects and provide a foundation for further investigating how NKTR-dependent mRNA processing contributes to craniofacial and brain development.

## METHODS

### Ethics

The human studies protocols were reviewed and approved by the Balıkesir University Clinical Research Ethics Committee (approval no.: 2026/7-14), the Institutional Review Board of Peking Union Medical College Hospital (approval no.: I-26PJ1518), the Institutional ethics review board of University of the Punjab, Lahore (approval no.: D/18/IERB, dated August 10, 2026) and University College of London, Institute of Child Health, Great Ormond Street Hospital for Children (R&D number: 12CM47). Written informed consent was obtained from the patients’ parents for the clinical and genetic evaluations performed within the scope of the study, the collection of blood samples, and the publication of the patients’ anonymized clinical data for scientific purposes. All participants provided written informed consent prior to study participation. The study was conducted in accordance with the guidelines of The Declaration of Helsinki. Participants did not receive compensation.

### Exome and genome sequencing analysis

For patient 1, genomic DNA was isolated from peripheral blood samples using the QIAgen EZ1 instrument and the EZ1&2 DNA Blood 200 µL Kit (QIAgen, cat. 951034). DNA concentration analysis was performed using Qubit (Thermo Fisher Scientific). WES was performed for diagnosis. ES was conducted using the Roche KAPA HyperExome 96 rxn kit with MGI DNBSEQ-G400 sequencer. Library preparation followed the manufacturer’s protocol, including enzymatic fragmentation, end-repair/A-tailing, adaptor ligation, and target enrichment with KAPA HyperExome probes. Enriched libraries were amplified, quantified with Qubit, pooled equimolarly, and converted to single-stranded circular DNA for DNB preparation. Sequencing was carried out using paired-end 150 bp chemistry. FastQ files were analyzed using the Genomize SEQ platform (v8.7.0) and human genome reference GRCh37/hg19.

Patient 2 underwent trio genome sequencing (trio-GS). Genomic DNA was extracted from peripheral blood samples obtained from the patient and her parents. DNA concentration was measured using a Qubit 3.0 Fluorometer (Thermo Fisher Scientific). Sequencing libraries were prepared from 0.2 μg of genomic DNA using the NEBNext Ultra DNA Library Prep Kit for Illumina (New England Biolabs, cat. E7645S). Sequencing was performed on an Illumina platform to generate 150-bp paired-end reads. FASTQ files were processed using the previously reported self-developed <u>P</u>eking <u>U</u>nion <u>M</u>edical College Hospital <u>P</u>ipeline (PUMP), which incorporates Sentieon for data processing^69–71^. Reads were aligned to the GRCh38/hg38 reference genome.

For Patient 3, genomic DNA was isolated from peripheral blood collected in EDTA tubes. Exome libraries were prepared with the Twist Human Core Exome 2.0 kit (Twist Bioscience), and sequencing was performed on an Illumina NovaSeq X Plus platform with 150 bp paired-end reads, corresponding to a mean raw coverage of about 100×. Reads were aligned to the GRCh38/hg38 reference genome with BWA-MEM. Single-nucleotide variants and small insertions/deletions were called with GATK v4.5 and then annotated. Variants were prioritized by population frequency in gnomAD v4.1, predicted functional impact and consistency with the clinical phenotype.

Patient 4 and 5 genetic analyses have been previously described^24^. For patient 6, DNA was extracted from buccal swab samples using the QIAsymphony Midi kit (QIAgen, cat. 931236) on an automated platform. The extracted material was subsequently quantified using a Qubit fluorometer, with a sample volume of 50 µL. Library construction (Illumina DNA with enrichment) and target region capture utilizing a custom kit (Twist Biosciences, v4) with probes covering all exonic and adjacent regions. Next-generation sequencing (NGS) was performed using sequencing-by-synthesis technology (Illumina NovaSeq X Plus). DNA reads were aligned to the GRCh38/h38 human genome reference sequence using the BWA-MEM software. Variant classification was based on the recommendations of the American College of Medical Genetics and Genomics^28^. This method was developed and validated by the laboratory.

### Cell culture, plasmid transfection and lentivirus infection

Murine NIH/3T3 fibroblasts (ATCC, cat. CRL-1658) were cultured as monolayer at 37 °C in a humidified CO_2_ incubator in complete High-glucose DMEM (Euroclone, cat. ECB7501L) supplemented with 10% fetal bovine serum (Thermo Fisher Scientific, cat. A5256701). For transfection, 3 × 10^4^ NIH/3T3 cells were seeded on glass coverslips in 24-well plates, grown in complete medium for 24 h and incubated for 24 h with 1 μg/mL expression vectors in presence of Lipofectamine 3000 (Thermo Fisher Scientific, cat. L3000015) following manufacturer’s instructions. The *pCMV6-Nktr-myc-DDK* vector (Origene, cat. MR220863) was employed to produce murine full length NKTR (NM_010918) and to introduce corresponding murine R754* and R1425G variants.

Murine O9-1 NCCs (Merck, cat. SCC049) were cultured on Geltrex-coated (Thermo Fisher Scientific, cat. A1413301) culture plates as monolayer at 37 °C in a humidified CO_2_ incubator as previously described^54,72^. To generate stable *Nktr* KD cells, O9-1 cells were infected with lentiviral particles expressing a *shRNA* against murine *Nktr* (Origene, cat. TL501477V) with a calculated MOI of 10; cells infected with lentiviral particles expressing scramble (*scr*) shRNA were used as controls (Origene, cat. TR30021V). At 48 h post infection, cells were selected with 1 μg/mL puromycin and KD efficiency was evaluated by qPCR as described below.

### Immunocytochemistry

NIH/3T3 cells were fixed with 4% paraformaldehyde (PFA) fixative solution for 15 min at room temperature and washed with PBS. Cells were then blocked and permeabilized with PBS 10% normal horse serum (Merck, cat. H0146) and 0.1% TritonX-100 (Merck, cat. X100) and incubated with either rabbit anti-myc tag (1:200; clone 71D10; Cell Signaling Technology, cat. 2278) or rabbit anti-HA tag (1:200; clone C29F4; Cell Signaling Technology, cat. 3724) and mouse anti-SRSF2 (1:200; clone SC-35; Merck, cat. S4045). Secondary antibodies used were Alexa Fluor 488- and Cy3-conjugated donkey anti-rabbit and anti-mouse Fab fragments (1:200; Jackson Immunoresearch). Nuclei were counterstained with DAPI (1 ug/mL; Cell Signaling Technology, cat. 4083).

### scRNA-seq analysis

Publicly available scRNA-seq datasets from mouse craniofacial tissues at E10.5-E12.5 (Zenodo Craniofacial Multiome Data)^38,73^ and mouse palatal shelves at E13.5-E15.5 (GSE205448)^39^ were re-analyzed using Scanpy library (v1.11.15)^74^ for Python (v3.10) as previously described^75^. UMAP embeddings were generated using cell cycle-regressed and batch-corrected data. Gene expression visualizations were generated using log-normalized expression values stored prior to regression and batch correction.

### Animals and tissue preparation

Timed-pregnant females of wild type C57/Bl6 mice (Charles Rivers Laboratories) were sacrificed by cervical dislocation to obtain E10.5, E12.5 and E14.5 embryos. Embryo heads were fixed for 3 h in 4% PFA, cryoprotected in 30% sucrose overnight and embedded in optimal cutting temperature (OCT) compound for cryosectioning. All in vivo experiments were conducted by certified personnel in compliance with the Animal Welfare Body of the University of Milan under license no. 5247B.N.QPE, and in agreement with the Italian Minister of Health and European regulations (Guideline 86/609/EEC; Directive 2010/63/EU).

*Sox9^fl/fl^;Wnt1-Cre/+;R26Rtomato* (*Sox9^fl/fl^;Wnt1-Cre*) mice were generated at the Francis Crick Institute (London, UK) crossing mouse lines previously described: *Sox9^fl/fl^* conditional targeted mutation, (MGI: 2429649)^21^; *Wnt1-Cre/+* targeted mutation and *R26Rtomato* targeted mutation (MGI: 3809523)^76^. All animal experiments carried out were approved under the UK Animals Scientific Procedures Act 1986 and under the project licenses n. 70/8560 and PP8826065. Husbandry, breeding, ear biopsies and vaginal plug (VP) checks were undertaken by the Biological Research Facility Team of the Francis Crick Institute. Mice were kept in individually ventilated cage (IVC) with access to food and water ad libitum. Genotyping of both animals and embryos was performed using Transnetyx. Timed-pregnant females of the *Sox9^fl/fl^;Wnt1-Cre* line were sacrificed by cervical dislocation 14 days after the VP to obtain E14.5 embryos. For RNA extraction, E14.5 frontonasal tissue was dissected out in sterile chilled PBS, snap frozen in liquid nitrogen and stored at -80°C. For ISH staining, embryonic heads were dissected out in chilled PBS and fixed by immersion in chilled 4% PFA at 4°C for 1 to 2 h, then washed once in PBS, cryopreserved in sucrose 30% overnight, then embedded in OCT, frozen on dry ice and stored at -80°C. Endogenous tomato signal was checked under a fluorescent dissection microscope as further confirmation of genotype.

*Danio rerio* (AB and Tübingen strains) was raised and bred at a temperature of 28°C with a 14-h light/10-h dark cycle. Animal care was performed in strict accordance with protocols approved by the Italian Ministry of Public Health and the University of Pisa Ethical Committee (authorization n. 13/2026-UT 06/05/2026), in compliance with EU legislation (Directive 2010/63/EU). Zebrafish embryos were obtained by natural spawning and cultured at 28°C in 1X E3 medium (5.0 mM NaCl, 0.17 mM KCl, 0.33 mM CaCl_2_, 0.33 mM MgSO_4_, 0.1% methylene blue). *nktr* zebrafish heterozygote embryos (sa37872) were purchased from KIT - European Zebrafish Resource Center (EZRC) and *nktr^-/-^* embryos were obtained by natural spawning (authorization n. 177/2026-PR 04/03/2026). They carry a nonsense variant in *nktr* gene (Gene ID: 323005; XM_001338036.8: c.2001G>A and XP_001338072, p.W630*).

### In situ hybridization (ISH)

Fluorescent ISH was performed on PFA-fixed 20 μm cryosections of mouse embryo heads at E14.5 with the RNAscope Multiplex Fluorescent Kit v2 (Bio-Techne, cat. 323270), following manufacturer’s protocol for fresh frozen sections. A specific probe was used to detect *Nktr* transcript (Ms-*Nktr*-C1; Bio-Techne, cat. 1569951-C1). Hybridization with probes against murine *Polr2a* and *Ppib* (Bio-Techne, cat. 320881) and a probe against the *Bacillus subtilis* dihydrodipicolinate reductase (*dapB*) gene (Bio-Techne, cat. 320871) were used as positive and negative controls, respectively (**Supplementary Fig. 2**).

ISH for murine *Nktr* on PFA-fixed 20 μm cryosections of mouse embryo heads at E14.5 from WT or *Sox9^fl/fl^*;*Wnt1-Cre* was performed as previously described^77^. The *Nktr* antisense riboprobe was synthetized via in vitro transcription using the following specific primers: fw 5’-CCACTCGAGTTTGGTGACGA-3’, rev 5’-<u>GGTAATACGACTCACTATAGGG</u>GCCTTCACATCCAGAGCACT-3’; the underlined sequence represents the T7 polymerase promoter.

Whole mount in situ hybridization (WISH) on zebrafish embryos was performed as previously described^78^. Digoxigenin-UTP labelled antisense RNA probes to detect *nktr* and *dlx2* were generated via in vitro transcription according to the manufacturer’s instructions (Roche, cat. 10999644001). The *dlx2* construct was kindly provided by Prof. Paul D. Henion^79^.

### Immunofluorescence labeling and histological staining

20 μm cryosections of mouse embryo heads from E10.5 to E14.5 were permeabilized with PBS 0.1% TritonX-100 and incubated with PBS 10% normal horse serum for 1 h at room temperature followed by incubation with primary antibodies overnight at 4°C. We used the following primary antibodies: rabbit anti-human NKTR (1:100; Invitrogen, cat. PA5-65671), goat anti-human SOX10 (1:100; R&D, cat. AF2864), rat anti-mouse PAX6 (1:200; clone W19167A; BioLegend, cat. 939801), mouse anti-mouse nTUBB3 (1:200; clone TUJ1; BioLegend, cat. MMS-435P). Immunofluorescence against SOX9 was performed after RNAscope staining following manufacturer’s protocol for protein co-detection using a rabbit anti-mouse SOX9 (1:200; gift from Prof. Michael Wegner)^80^. Suitable anti-mouse, goat, rat or rabbit Alexa488-, Cy3- and Alexa647-conjugated donkey Fab secondary antibodies were used (1:200; Jackson Immunoresearch). Nuclei were counterstained with DAPI (1 ug/mL; Cell Signaling Technology, cat. 4083).

Zebrafish embryos immunofluorescence was performed as previously described^78^ using rabbit anti-sox9a (1:300; GeneTex, cat. GTX128370) and mouse anti-huC/huD (1:100; clone 16A11; Invitrogen, cat. A-21271). Secondary antibodies were Alexa488 goat anti-rabbit and Alexa594 goat anti-mouse (1:500; Invitrogen).

Cartilage staining with Alcian Blue was performed according to Masson et al.^81^. Zebrafish larvae were fixed in 4% PFA in 1X PBS at 5 days post fertilization (dpf) for 2 h at room temperature. After washing in PBT (PBS 0.1% Tween-20), they were bleached in a mixture of 10% H_2_O_2_/1% KOH for 1 h or until the eyes were sufficiently translucent. Larvae were rinsed twice in PBT, transferred into a filtered Alcian Blue solution (1% HCl, 70% ethanol, 0.1% Alcian Blue) and stained overnight. Specimens were cleared in acidic ethanol (5% HCl, 70% ethanol) for 4 h, dehydrated in an ethanol series and stored in 100% glycerol.

### RNA extraction and quantitative PCR

Total RNA was obtained from O9-1 cells upon Trizol/chloroform extraction and 1 μg of RNA was retrotranscribed to complimentary (c) DNA using random hexamer-based High-Capacity cDNA Reverse Transcription Kit (Thermo Fisher Scientific, cat. 4374967). Quantitative PCR (qPCR) was performed on CFX96 Real-Time PCR system (Bio-Rad) using Luna Universal qPCR Master Mix (New England Biolabs, cat. M3000) with SYBR Green.

Total RNA was extracted from E14.5 frontonasal tissue using RNeasy Plus Micro kit (QIAgen, cat. 74134) and quantified with NanoDrop (Thermo Fisher Scientific). cDNA was synthetized from 250 ng of extracted RNA in 1X qScript cDNA SuperMix (Quantabio, cat. 95048) diluted in RNase free water and incubated on the Tetrad 2 Thermal Cycler following the indicated reverse transcription protocol. Resulting cDNA was diluted in RNase free water at a final concentration of 200 ng/µL. Transcripts were quantified with qPCR, mixing 800 ng of cDNA in 1X ABsolute QPCR SYBR Green ROX Mix (Thermo Fisher Scientific, cat. AB1163A) and 40 nM of primer mix (forward and reverse primers were pre-mixed). The following specific primers were employed: mouse *Sox9*: fw 5’-AAGAAAGACCACCCCGATTACA-3’, rev 5’-CAGCGCCTTGAAGATAGCATT-3’; mouse *Nktr*: fw 5’-ACAGTTACCACCGAGGCAGA-3’, rev 5’-TCGGTCACTTTCACTGTCAGAGC-3’; mouse *Gapdh*: fw 5’-TTCACCACCATGGAGAAGGC-3’, rev 5’-CCCTTTTGGCTCCACCCT-3’).

Zebrafish embryos (30 per experimental group) were fixed in RNAprotect Tissue Reagent (QIAgen, cat. 76104). Total RNA was extracted from zebrafish embryos using RNeasy Mini Kit (QIAgen, cat. 74104) according to manufacturer’s instructions. cDNA was synthesized from total RNA using QuantiTect Reverse Transcription Kit (QIAgen, cat. 205311) and qPCR was performed following the manufacturer’s protocol of GoTaq qPCR Master Mix (Promega, cat. A6001). Samples were amplified using QuantStudio 5 Real-Time PCR System and data were analyzed with QuantStudio Design and Analysis software (v1.5.2). The following primers were used: *nktr* (fw 5’-GGGCTCGATCATCCAAGAGG-3’; rev 5’-TCTAGAACGAGACCGTGACC-3’), *eif1a* (fw 5’-AGAAGATCGACCGTCGTTCTG-3’; rev 5’-CTCATGTCACGCACAGCAAAG-3’).

The quantification cycle (ΔCq) value and the ΔΔCq were calculated relative to control samples using Cq threshold values normalized to the housekeeping genes *Gapdh* or *eif1a*.

### Microinjections in zebrafish zygotes

Microinjections were performed into the yolk sac of one-cell stage embryos using a FemtoJet microinjector (Eppendorf). In all experiments 200 pg of GFP capped mRNA per embryo were co-injected to verify successful injections using a fluorescence stereomicroscope. Capped mRNAs injected were synthesized using mMESSAGE mMACHINE (SP6 or T3) transcription kit (Thermo Fisher Scientific, cat. AM1340 and AM1348), following manufacturer’s instructions. DNAse treatment to remove template DNA was followed by ammonium acetate addition, phenol/chloroform extraction and isopropanol precipitation, according to the kit procedures.

*nktr* morpholino (*nktr*-MO) and standard control morpholino (ctrl-MO) were obtained from Gene Tools, LLC (Philomath). Injected MO amounts were: 1 pmol *nktr*-MO (5’-AATGTCAAATCTTACCTGGTTCTCT-3’) or 1 pmol ctrl-MO (5’-CCTCTTACCTCAGTTACAATTTATA-3’) per embryo. In all experiments, *nktr* MO-injected embryos were compared with ctrl MO-injected embryos at the same developmental stage.

To perform gene gain of function experiments, *sox9a* or *sox9b* capped mRNA were injected (200 pg per embryo). In all experiments, embryos injected with *sox9a* or *sox9b* mRNA were compared with embryos injected with the only *GFP* mRNA at the same developmental stage.

CRISPR-RfxCas13d system was used to induce transient KD^82^ of *nktr* mRNA by using a specific gRNA. The injected amounts were 200 pg of *RfxCas13d* capped mRNA and 300 pg of gRNA per embryo. The gRNA (5’-<u>UACCCCUACCAACUGGUCGGGGUUUGAAAC</u>UGUUACCACUGCUUGGAUCCCUU-3’) was designed on *nktr* mRNA sequence: the underlined sequence binds to RfxCas13d protein, while the remainder is a target-specific sequence for the *nktr* mRNA. To validate *nktr* mRNA KD, qPCR experiments were performed as described above.

In all experiments, embryos injected with CRISPR-RfxCas13d system were compared with embryos injected with the only GFP mRNA at the same developmental stage.

### Identification and visualization of SOX9 candidate binding sites in *NKTR* locus

SOX9 candidate binding sites in *NKTR* loci were identified using the position frequency matrix (PFM) for human SOX9 was obtained from JASPAR2018^83^ (matrix MA0077.1, SELEX-derived). The R package “PWMEnrich” (R, 2015, standard settings) was used to obtain a Position Weight Matrix (PWM) and to find matches in the *NKTR* gene region of the mouse (mm10), human (hg38) and zebrafish (danRer11) genomes, using sequences from the UCSC Genome Browser. Hits were saved as a .bed file and uploaded onto the UCSC genome browser for visualization purposes. The scan covered both strands and returned 9 bp matches, each labelled as “sense” (matches the forward PWM) or “antisense” (reverse complement): 34 sites in mouse, 35 in human and 33 in zebrafish. For each specie, the exon/intron structure of *NKTR* and its immediate flanking gene(s) was fetched from the UCSC REST API (api.genome.ucsc.edu, track=refGene/ncbiRefSeq), using RefSeq transcripts NM_010918 (mouse, mm10) and NM_005385.4 (human, hg38). No curated RefSeq (NM_) transcript exists for zebrafish *nktr*; the representative model XM_009297408.3 (danRer11) was used instead.

### Computational validation of the SOX9 binding sites

The per-site evolutionary conservation was scored as the mean per-base phyloP value across each site’s 9 bp window, using UCSC’s precomputed multi-species alignments fetched via the REST API: ‘phyloP60wayAll’ (mm10, 60 vertebrate genomes) for mouse and ‘phyloP100way’ (hg38, 100 vertebrate genomes) for human. No equivalent multi-species conservation track exists for zebrafish (danRer11) on UCSC. Sites with mean phyloP > 1.0 were flagged as “most conserved” and marked with a diamond outline in the locus figure. Validation of putative SOX9 binding sites was further explored with ReMap2022 (remap.univ-amu.fr), an aggregate, uniformly reprocessed (MACS2) catalogue of every public ChIP-seq/CUT&RUN dataset per transcription factor, which we queried for SOX9 peaks. Non-redundant peak catalogues were downloaded directly (storage/remap2022/{genome}/MACS2/TF/SOX9/..bed.gz) for mouse (mm10) and human (hg38); no zebrafish genome build exists in ReMap. Each site coordinate was intersected against these peaks. Validated peaks are marked with a star in the locus figure. As a targeted literature follow-up, the single most tissue-relevant published SOX9 ChIP-seq dataset identified by manual literature search was Weider et al., EMBO Reports 2018 (SOX9 ChIP-seq in mouse glial precursor cells, GEO: GSE117997). This was downloaded directly (its own published peak list, mm9, MACS2) and checked independently for a called peak at *Nktr*, since this is the dataset most likely underlying ReMap’s “glial-progenitor-cell” annotation at this locus.

### Data analysis, use of AI and code availability

All analyses related to putative SOX9 binding sites around *Nktr* locus was performed in Python 3 using ‘matplotlib’, ‘urllib’/’json’ for REST API calls. Live data sources: `api.genome.ucsc.edu` (genome sequence, gene models, conservation tracks), `jaspar.elixir.no` (position frequency matrix), ‘remap.univ-amu.fr’ (ChIP-seq peak catalogues), `ncbi.nlm.nih.gov/geo` (published dataset GSE117997). All queries were made in August 2026. The Sonnet 5.5 AI model from Claude (Anthropic) was used for supporting code and methods writing.

### RNA sequencing

RNA samples from O9-1 cells were quantified using Qubit 4.0 Fluorometer (Life Technologies) and their integrity checked with Agilent 5600 Fragment Analyzer (Agilent Technologies); samples with RQN (RNA quality number) > 9.0 were employed for sequencing. Prior to library preparation, normalized total RNA was treated with ERCC Ex-fold RNA reagent (Thermo Fisher Scientific, cat. 4456739) and rRNA depleted using NEBNext rRNA Depletion Kit (Human/Mouse/Rat) (New England Biolabs, cat. E7400). Libraries were prepared using NEBNext Ultra II RNA Library Prep Kit for Illumina according to manufacturer’s recommendations (New England Biolabs, cat. E7770), validated with the Agilent 5600 Fragment Analyzer and quantified by using Qubit 4.0 Fluorometer. Libraries were multiplexed on a flow-cell and sequenced with an Illumina NovaSeq instrument according to the manufacturer’s instructions in a 2 × 150 paired-end configuration at a sequencing depth > 90 million reads per sample. Image analysis and base calling was conducted by the NovaSeq Control Software v1.8.1.

### RNA sequencing analysis

Sequence reads were trimmed using BBDuk (v39.08, RRID:SCR_016969), then mapped onto the mouse GRCm39 reference genome^84^ (available on ENSEMBL using the STAR aligner (v2.7.11b)^85^. Unique gene hit counts were summarized with featureCounts (v2.1.1)^86^; differentially expressed genes were identified with DESeq2 (v1.44.0)^87^ package for the R (v4.5.3) programming language.

Data was analyzed/charted with the seaborn (v0.13.2)^88^, scikit-learn (v1.7.1)^89^, numpy (v1.26.4)^90^, pandas (v2.2.0)^91^ libraries for the Python (v3.13.12) programming language. The STRING database^35^ was queried with reString (v0.1.21)^92^ to perform functional enrichment analysis.

Differential splicing events were computed with rMATS (v4.3.0)^56^ and visualized with rmats2sashimiplot (v4.0.0)^93^. Principal component analysis (PCA) was computed on PSI values.

### Image acquisition

Brightfield images of mouse tissues were acquired with IS Capture software (v3.6.7, TiEsseLab). Zebrafish embryo images for in situ hybridization, Alcian blue staining, and sox9a immunofluorescence were acquired using a Nikon SMZ1500 stereomicroscope equipped with a digital camera and LAS software (Leica). For huC/huD immunofluorescence, images were captured using a Nikon Eclipse Ti2 confocal microscope. The same magnification was always maintained within each control and treated image pair.

High magnification confocal images of cells and mouse tissues were acquired with a Zeiss LSM900 laser scanning confocal microscope equipped with Zeiss Axiocam 305 camera and the following objectives: 2.5× EC Plan NeoFluar M27 (NA 0.085), 10× Plan-Apochromat M27 (NA 0.45), 40× Plan-Apochromat Oil DIC VIS-IR M27 (NA 1.30), 63× Plan-Apochromat Oil DIC M27 (NA 1.40). DAPI, Alexa488, Cy3 and Alexa647 were excited at 405, 488, 561 and 640 nm and observed at 400-605, 410-545, 535-617 and 645-700 nm, respectively. 1024 × 1024 pixels images were captured in a stepwise fashion over a defined z-focus range corresponding to all visible fluorescence within the sample. Maximum projections of the z-stack were performed post-acquisition with ZEN 3.0 Suite software (Zeiss). Adobe Photoshop CC2019 (v20.0.7, Adobe) and ImageJ (v1.54g, NIH) software were used to obtain the presented images.

### Statistics

Statistical tests employed and number of samples analyzed are outlined in figure legends and were conducted when the experiment had been performed a minimum of 3 times on a minimum of 3 distinct samples, using Prism software (v8.2.1, GraphPad). In zebrafish qPCR experiments, graphs are representative of three independent experiments. Expression studies has been performed a minimum of 2 independent times on distinct biological samples. Data are presented as mean ± SD. Results are considered significant with a *P* value less than 0.05.

## DATA AVAILABILITY

All data supporting the findings described in this manuscript are available in the article and its Supplementary Information files. All unique materials are readily available from the authors upon request. The exome sequencing data are available under restricted access due to ethics restrictions on storing and sharing our pediatric patient exome data. These data will have controlled access and will be limited to individuals who enter a research agreement; use of these genomic data will be restricted to those named on the agreement, and exome data will be patient de-identified. NKTR Q370* variant has been deposited in ClinVar database under accession code VCV004857728.1. The R169* variant has been submitted to ClinVar and is currently under evaluation (Submission ID: SUB16598699). The bulk RNA-seq expression data will be deposited in GEO NCBI repository upon manuscript acceptance.

The scRNA-seq data of mouse craniofacial development used in this study are available in Zenodo (doi: 10.5281/zenodo.14675171) and GEO NCBI (GSE205448) repositories.

In addition, the following databases and online tools were used: gnomAD (https://gnomad.broadinstitute.org/), predNMD (https://compbio.berkeley.edu/proj/prednmd/), NMDetective (https://doi.org/10.6084/m9.figshare.7803398), VarSome (https://varsome.com), NucPred (https://nucpred.bioinfo.se/nucpred/), SubCell Barcode (https://lehtio-lab.se/subcellbarcode), cNLS mapper (http://nls-mapper.iab.keio.ac.jp), cNLStradamus (http://www.moseslab.csb.utoronto.ca/NLStradamus), STRING (https://string-db.org/), IntAct (https://www.ebi.ac.uk/intact/home), BioGRID (https://thebiogrid.org/).

## ACKNOWLEDGEMENTS

This work received support from: Italian Fondazione Telethon (GMR22T1054) to A.C.2; the European Union – NextGenerationEU under the Italian National Recovery and Resilience Plan (PNRR), Project number: P20229PKZC – Tittle: Combining tailored in silico, in vitro and in vivo models to unveil new NKTR functions associated with rare neurodevelopmental disorders - PI: Michela Ori - CUP I53D23005900001.

This research was funded in part by the CAMS Innovation Fund for Medical Sciences (CIFMS, 2024-I2M-TS-002 and 2026-I2M-SXZX5-01 to N.W. and Peking Union Medical College Hospital Talent Cultivation Program (Category A) No. ULJ11240 to N.W.

The authors are grateful to the patients and their families for participating in this study.

The authors also thank Dr. Uliano Guerrini, Dr. Antonella Lettieri, Dr. Ludovica Cotellessa, Dr. Miriam Llorian Sopena, Dr. Abigail Tucker and Dr. Francesco Lavezzari for technical help or for sharing materials. They acknowledge the Department of Pharmacological and Biomolecular Sciences (DiSFeB) of University of Milan for granting access to the high-performance computing resource XLence.

The authors further acknowledge the genetics, clinical, and laboratory teams at Peking Union Medical College Hospital for their collaboration and support, as well as the Clinical Biobank (ISO 20387) at Peking Union Medical College Hospital, Chinese Academy of Medical Sciences, for sample deposition and management. Finally, the authors thank Ekitech Technology Inc., GeneSeeq Technology Inc., and Zhejiang Biosan Biochemical Technologies for sequencing and technical support.

Some of the figures were prepared using Biorender.com (agreement #MA2A9MERT0).

## AUTHOR CONTRIBUTIONS

Conceptualization: A.C.2, M.O.2, R.O.

Methodology: R.O., S.M.1, F.A., M.O.1, S.M.2, A.C.1, S.Z., G.U., A.H.M

Investigation: R.O, M.O.1, S.M.1, F.A., H.A., A.J.J.P., D.C., K.X., S.T., R.M.d.F., M.U.G.

Visualization: R.O., F.A., S.M.1, M.O.2, S.M.2

Funding acquisition: A.C.2, M.O.2, N.W., T.V., H.B.

Supervision: A.C.2, M.O.2, R.O., T.V., H.B.

Writing-original draft: R.O., H.A, A.C.2, M.O.2, H.B.

Software: R.O., S.M.2, A.C.1

Formal analysis: R.O., S.M.1, F.A., M.O.1, H.A., A.C.1, K.X., S.T., R.M.d.F.

Resources: N.W., M.M., T.V., R.L., Z.E., K.H., A.P, H.S.M, A.H.M., F.P.M.

