## Supplemental material for "Biallelic *NKTR* variants define a neurodevelopmental spliceosomopathy with craniofacial and brain abnormalities"

#### EXTENDED DATA

#### Extended Data Figure 1

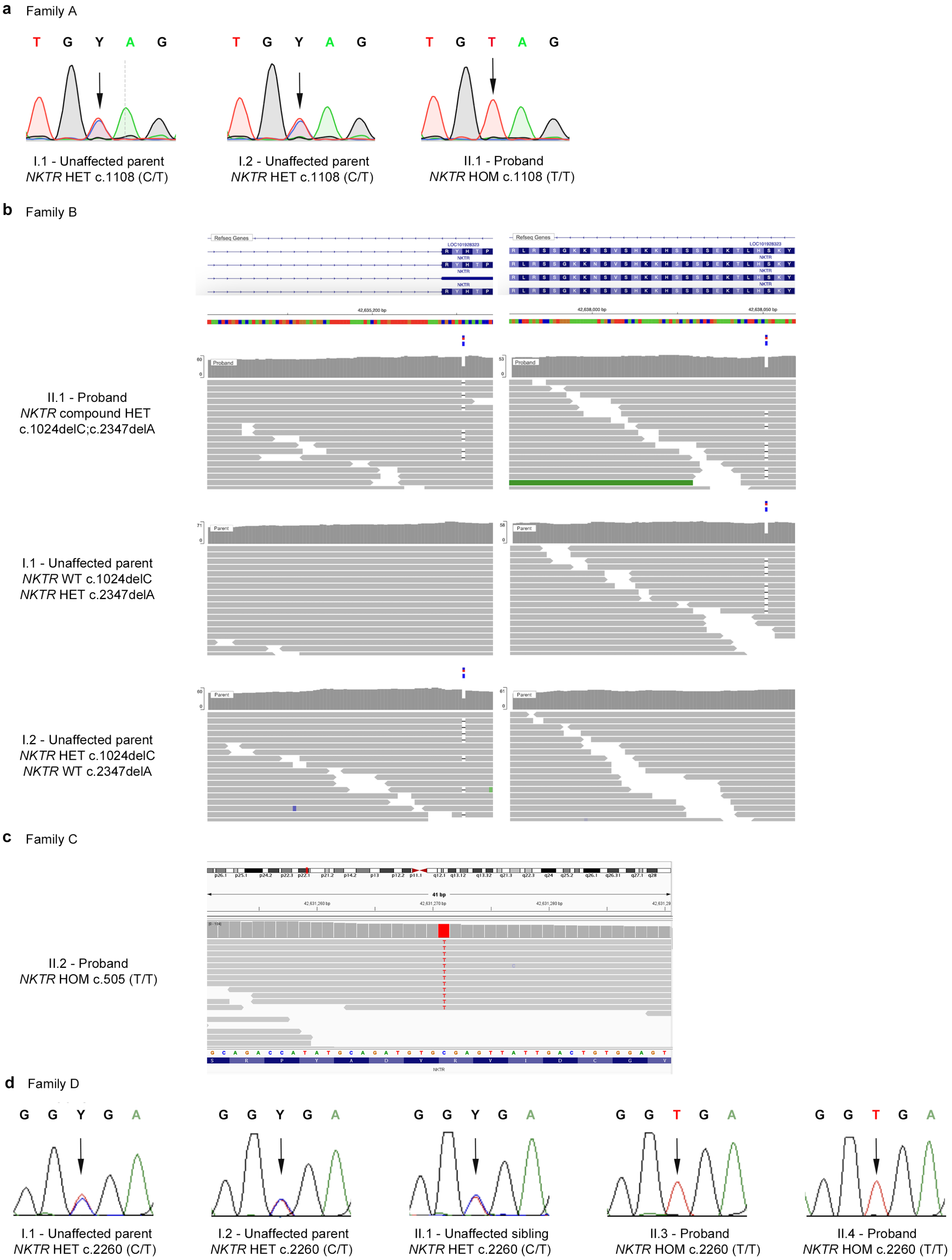

**Extended Data Fig. 1. Sanger sequencing of probands carrying biallelic *NKTR* variants**

**a.** Electropherograms of index family A members. Proband (II.1) showed the c.1108C>T substitution in homozygous state (T/T), while the unaffected parents (I.1 and I.2) showed the c.1108C>T substitution in heterozygous state (C/T, indicated as Y). Black arrows indicate the position c.1108.

**b.** Integrative Genomics Viewer (IGV) screen capture of *NKTR* gene for index family B members showing reads at genomic position 42635149-42635236 (left) and 42637975-42638059 (right) aligned to the GRCh38/hg38 reference genome. Proband (II.1) showed both the c.1024delC and c.2347delA deletions in heterozygous state. The unaffected parents (I.1 and I.2) showed the c.2347delA or c.1024delC deletions in heterozygous state, while being WT for the other allele.

**c.** Integrative Genomics Viewer (IGV) screen capture of *NKTR* gene in Patient 3 (Family C, proband). Showing exome sequencing reads across a 41 bp window (genomic position 42631251–42631291) aligned to the GRCh38/hg38 reference genome. At position 42631271, all 85 high-quality reads (85/85, 100%) carry a thymine in place of the reference cytosine (red bar in the coverage track). This shows the c.505C>T substitution in the homozygous state (T/T). The change converts the arginine codon CGA to the stop codon TGA, p.(R169*). The reference sequence and amino acid translation of NKTR (NM_005385.4) are shown below the reads.

**d.** Electropherograms of index family D members. Probands (II.3 and II.4) showed the c.2260C>T substitution in homozygous state (T/T), while the unaffected parents (I.1 and I.2) and sibling (II.1) showed the c.2260C>T substitution in heterozygous state (C/T, indicated as Y). Black arrows indicate the position c.2260.

Abbreviations: WT, wild type; HET, heterozygous; HOM, homozygous.

### Extended Data Figure 2

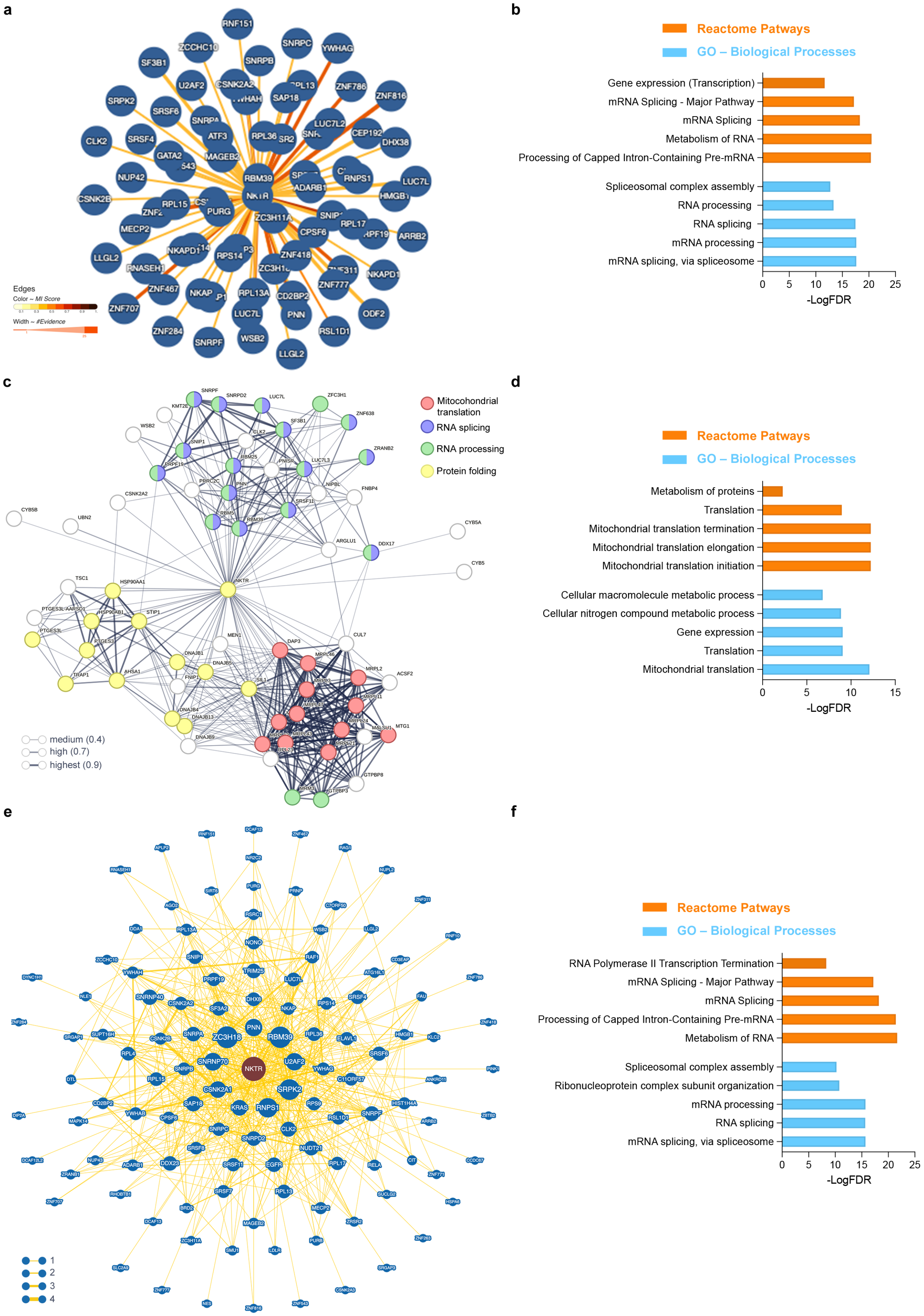

**Extended Data Fig. 2. NKTR interactome is correlated to mRNA processing.**

**a,b.** Human NKTR interaction network based on IntAct database (**a**) and functional enrichment analysis of NKTR interactors showing top 5 enriched pathways based on Reactome (orange) and Gene Ontology Biological Processes (light blue) annotations (FDR < 0.01, **b**). In (**a**), the line width represents the strength of the interaction, while yellow-to-red color gradient represents increasing MIscore (cutoff = 0.3).

**c,d.** Human NKTR interaction network based on STRING database (**c**) and functional enrichment analysis of NKTR interactors showing top 5 enriched pathways based on Reactome (orange) and Gene Ontology Biological Processes (light blue) annotations (FDR < 0.01, **d**). In (**c**), yellow, green, blue and red nodes represent proteins belonging to protein folding, RNA processing, RNA splicing and mitochondrial translation pathways, respectively; the line width represents the strength of the interaction (cutoff = 0.4).

**e,f.** Human NKTR interaction network based on physical interactions from BioGrid database (**e**) and functional enrichment analysis of NKTR interactors showing top 5 enriched pathways based on Reactome (orange) and Gene Ontology Biological Processes (light blue) annotations (FDR < 0.01, **f**). In (**e**), the line width represents the number of evidence for each interaction (> 1).

### Extended Data Figure 3

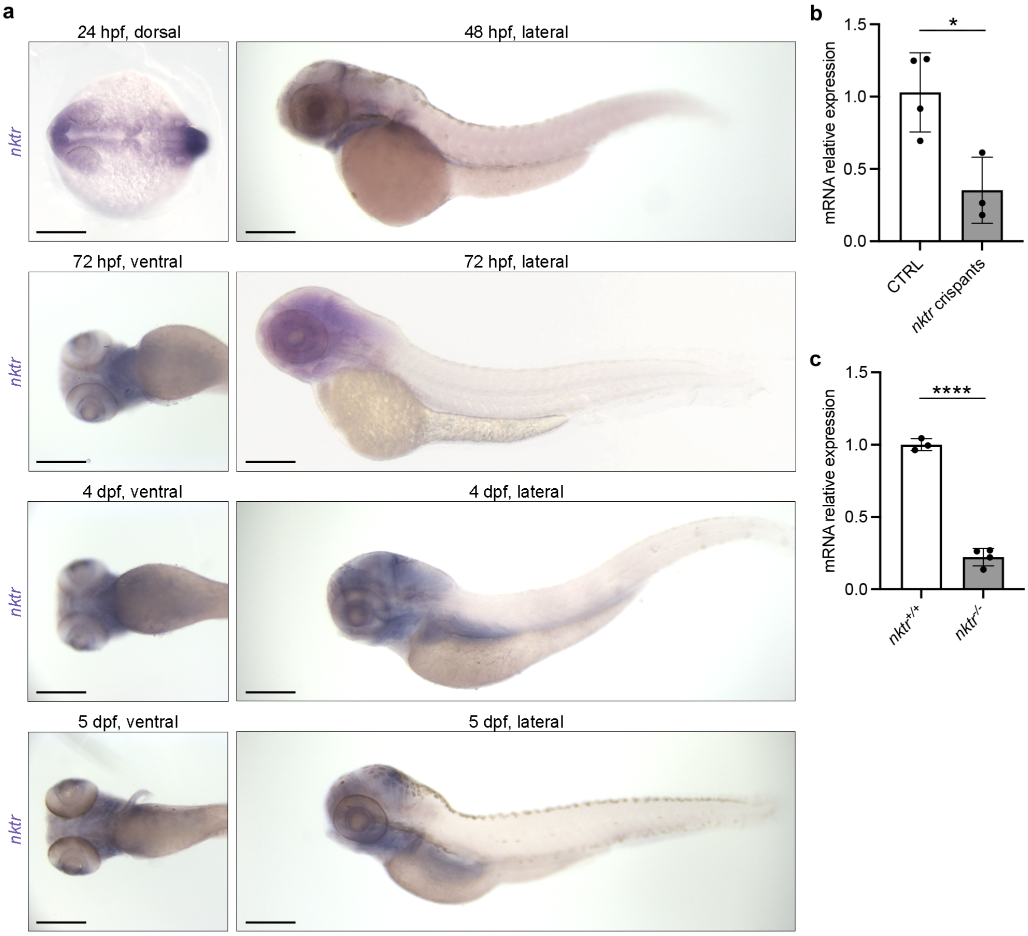


**Extended Data Fig. 3. *nktr* transcript is expressed in the developing head of zebrafish embryos and it is downregulated upon Cas13-mediated knock down and in *nktr* mutants.**

**a.** Time course WISH analysis of *nktr* expression from 24 hpf to 5 dpf. Dorsal and lateral views, respectively, of *nktr* hybridized embryos.

**b.** *nktr* qPCR profile at 48 hpf stage in *nktr* crispant (n = 3 independent experiments) and control embryos (n = 4 independent experiments; $P = 0.0183$). Cq values are normalized to *eif1a* gene expression.

**c.** *nktr* qPCR profile at 48 hpf stage of $nktr^{+/+}$ (n = 3 independent experiments) and $nktr^{-/-}$ embryos (n = 4 independent experiments) showing the activation of nonsense mediated decay (NMD) in null embryos ($P = 2.65 \times 10^{-6}$). Cq values are normalized to *eif1a* gene expression.

Abbreviation: hpf, hours post fertilization; dpf, days post fertilization.

Scale bar: 300 µm (**a**, left panels), 200 µm (**a**, right panels).

Data are expressed as mean ± SD. *$P < 0.05$ and ****$P < 0.0001$ after two-tailed unpaired Student’s *t* test

### Extended Data Figure 4

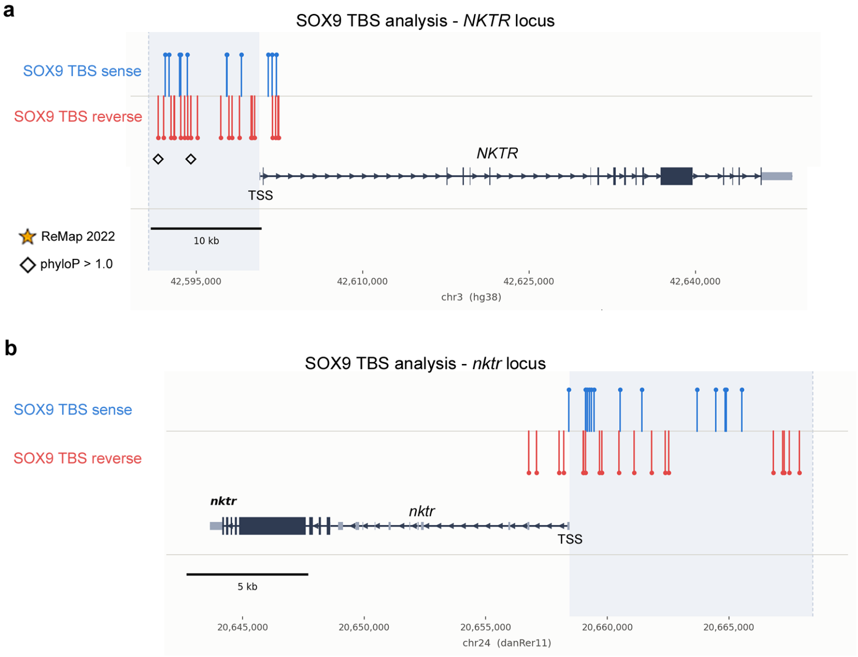


**Extended Data Fig. 4. SOX9 binding sites are present on human and zebrafish *NKTR*/*nktr* promoters.**

**a, b.** Schematic representation of human (**a**) and zebrafish (**b**) *NKTR*/*nktr* promoters and genes. The genomic region 10 kb upstream to the TSS is highlighted in light gray; black and gray boxes represent exons of the coding DNA sequence (CDS) and untranslated region (UTR), respectively. Putative SOX9 binding sites on the sense (blue) and antisense (red) strand are depicted with pins. Black diamonds represent evolutionary conserved SOX9 binding sites (phyloP > 1.0); yellow star represents experimentally validated binding sites retrieved in ReMap2022.

Abbreviations: TBS, transcription factor binding site; TSS, transcription start site.

### Extended Data Figure 5

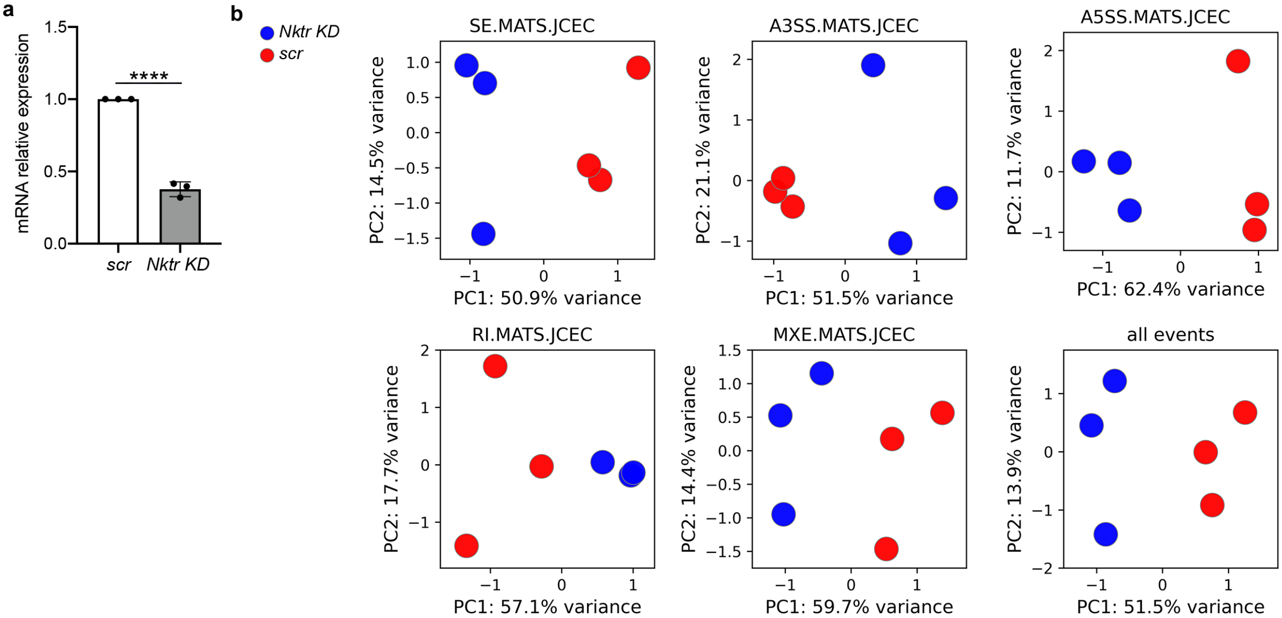



**Extended Data Fig. 5. Efficient *Nktr* downregulation alters splicing events.**

**a.** qPCR analysis for *Nktr* transcript in O9-1 cells from *scr* (n = 3) and *Nktr KD* (n = 3) samples calculated relative to controls using *Gapdh*-normalized Cq threshold values ($P = 2.94 \times 10^{-5}$).

**b.** Principal component analysis (PCA) of splicing events belonging to each class in *scr* and *Nktr* KD O9-1 cells. PCA was performed using PSI values of significant events (FDR < 0.05) with a $|\Delta PSI| > 0.05$.

Abbreviations: PC, principal component; FDR, false discovery rate; PSI, percentage spliced in.

Data are expressed as mean ± SD. ****$P < 0.0001$ after two-tailed unpaired Student’s *t* test

### Extended Data Table 1

**Extended Data Table 1. Main clinical findings of the six identified patients.**
N/A: not available or unknown; yo: years old; FT: full term; wks: weeks; C-section: Caesarean section; ASD: autism spectrum disorder.

| Patient ID | Patient 1 | Patient 2 | Patient 3 | Patient 4 | Patient 5 | Patient 6 |
| --- | --- | --- | --- | --- | --- | --- |
| **NKTR variants** | p.Q370*<br>Homozygous | p.H342Tfs*31,<br>p.S783Vfs*13,<br>Compound heterozygous | p.R169*<br>Homozygous | p.R754*<br>Homozygous | p.R754*<br>Homozygous | p.R1434G<br>Homozygous |
| **Karyotype** | 46, XY | 46, XX | 46, XX | 46, XY | 46, XY | 46, XY |
| **Gestation age, weight at birth** | FT C-section, 2.4 kg | FT, 3 kg | 30 wks, 1.6 kg | FT, 2.8 kg | 36 wks C-section, N/A | 39 wks C-section, 2.6 kg |
| **Facial dysmorphism** | Long face, bitemporal narrowing, medially sparse and laterally downslanting eyebrows, narrow palpebral fissures, deep-set eyes, periorbital fullness, full cheeks, a broad nasal tip, hypoplastic alae nasi, a low-set and short columella, a flat philtrum, prominent nasolabial folds, a thin upper lip, a bifid tongue tip, high-arched palate, enamel hypoplasia, widely spaced maxillary central | Epicanthal folds, hypertelorism, narrow palpebral fissures, sparse and laterally downslanting eyebrows, broad nasal tip, smooth philtrum | Thick eyebrows with possible synophrys, facial hypertrichosis, low anterior hairline, long eyelashes, short nose with broad nasal tip, open-mouth posture, widely spaced upper incisors | Unusual prominent staring eyes and nasal bridge, brachycephaly, synorphrys, beaked nose, small mouth and chin, high palate and pointed ears with an over folded helix. | Small round head, beaked nose, thin upper lips, slightly unfolded left helix and protruding ears | Prominent forehead, telecanthus, depressed nasal bridge, small nose, full cheeks, pointed chin, high arched palate |

| | | | | | | |
|---|---|---|---|---|---|---|
| | incisors, hypodontia, small earlobes | | | | | |
| **Micro/macrocephaly** | Microcephaly | Microcephaly | Microcephaly | Microcephaly | Microcephaly | Macrocephaly |
| **Intellectual disability** | ASD | Severe | Moderate | Severe | Mild | Mild |
| **White matter** | Normal | N/A | N/A (cranial ultrasound normal; MRI not performed) | Normal | Normal | Diffuse white matter hypersignal on T2 and FLAIR |
| **Developmental delay** | Global developmental delay | Global developmental delay | Motor milestones partly achieved | Global developmental delay | Global developmental delay | Mild developmental delay |
| **Genitourinary findings** | Bilateral cryptorchidism, micropenis | N/A | N/A | Bilateral cryptorchidism, hypoplastic scrotum | Bilateral cryptorchidism; micropenis | N/A |
| **Other findings** | Adenoid hypertrophy, mild bilateral optic disc pallor, tapering fingers, complex palmar creases, increased laxity of the interphalangeal and metacarpophalangeal joints, generalized hypertrichosis, hypogammaglobulinemia | Dental anomalies, translucent skin, joint laxity, arachnodactyly, severe kyphoscoliosis | Severe postnatal growth failure; EEG suggestive of generalized seizure disorder; eosinophilia; lymphopenia; fecal occult blood; postnatal CMV infection, treated | Transverse palmar creases, adducted thumbs and small finger nails, right metatarsus varus, small toe nails. | Anorectal malformation, short crowded toes with tapered feet and mild 2/3/4 syndactyly, hirsutism, hearing loss | Lower limbs hyperreflexia |

### Extended Data Table 2

**Extended Data Table 2. Genes undergoing MXE events are associated to neurodevelopmental disorders with craniofacial dysmorphisms**
PSI, percentage spliced in; OMIM, Online Mendelian Inheritance in Man

| Gene | ΔPSI | Disease | OMIM |
|---|---|---|---|
| ACBD6 | -0.056 | Neurodevelopmental disorder with progressive movement abnormalities | 620785 |
| ARID1B | -0.13<br>-0.076 | Coffin-Siris syndrome 1 | 135900 |
| BPTF | 0.057 | Neurodevelopmental disorder with dysmorphic facies and distal limb anomalies | 617755 |
| CAMSAP1 | -0.077 | Cortical dysplasia, complex, with other brain malformations 12 | 620316 |
| CDC45 | -0.069 | Meier-Gorlin syndrome 7 | 617063 |
| CKAP2L | -0.165 | Filippi syndrome | 272440 |
| CNOT1 | -0.177<br>0.069 | Vissers-Bodmer syndrome | 619033 |
| COL1A2 | 0.073 | Osteogenesis imperfecta, type II, III, IV | 166210,<br>259420,<br>166220 |
| DEPDC5 | -0.111 | Developmental and epileptic encephalopathy 111 | 620504 |
| DHPS | -0.097 | Neurodevelopmental disorder with seizures and speech and walking impairment | 618480 |
| EFEMP1 | 0.064 | Cutis laxa, autosomal recessive, type ID | 620780 |
| ERCC6 | -0.145 | Cockayne syndrome, type B | 133540 |
| FBXO11 | -0.052 | Intellectual developmental disorder with dysmorphic facies and behavioral abnormalities | 618089 |
| FBXW7 | -0.115 | Developmental delay, hypotonia, and impaired language | 620012 |
| GNB1 | -0.053 | Intellectual developmental disorder, autosomal dominant 42 | 616973 |
| HUWE1 | -0.103<br>0.064 | Intellectual developmental disorder, X-linked syndromic, Turner type | 309590 |
| KNL1 | 0.075 | Microcephaly 4, primary, autosomal recessive | 604321 |
| LTBP1 | 0.068 | Cutis laxa, autosomal recessive, type IIE | 619451 |
| MED17 | 0.076 | Microcephaly, postnatal progressive, with seizures and brain atrophy | 613668 |
| MFF | -0.099 | Encephalopathy due to defective mitochondrial and peroxisomal fission 2 | 617086 |
| MID1 | 0.134 | Opitz GBBB syndrome | 300000 |
| NIPBL | -0.073 | Cornelia de Lange syndrome 1 | 122470 |
| PDCD6IP | -0.058 | Microcephaly 29, primary, autosomal recessive | 620047 |
| PIGQ | -0.069 | Multiple congenital anomalies-hypotonia-seizures syndrome 4 | 618548 |
| PNKP | 0.179 | Microcephaly, seizures, and developmental delay | 613402 |
| POLA1 | 0.065<br>0.111 | Van Esch-O'Driscoll syndrome | 301030 |
| SEC31A | -0.176<br>0.060 | Halperin-Birk syndrome | 618651 |
| SEPHS1 | 0.070 | Ververi-Brady syndrome 2 | 621325 |

| | | | |
|---|---|---|---|
| SOX5 | 0.202 | Lamb-Shaffer syndrome | 616803 |
| STAG1 | -0.103 | Intellectual developmental disorder, autosomal dominant 47 | 617635 |
| TANC2 | -0.074 | Intellectual developmental disorder with autistic features and language delay, with or without seizures | 618906 |
| THOC2 | -0.087 | Intellectual developmental disorder, X-linked syndromic, Kumar type | 300957 |
| TNPO2 | 0.060 | Intellectual developmental disorder with hypotonia, impaired speech, and dysmorphic facies | 619556 |
| TNRC6B | -0.145 | Global developmental delay with speech and behavioral abnormalities | 619243 |
| TRAPPC14 | -0.093 | Microcephaly 25, primary, autosomal recessive | 618351 |
| TUSC3 | -0.070 | Intellectual developmental disorder, autosomal recessive 7 | 611093 |
| U2AF2 | -0.070 | Developmental delay, dysmorphic facies, and brain anomalies | 620535 |
| UBE3C | -0.066 | Neurodevelopmental disorder with absent speech and movement and behavioral abnormalities | 620270 |
| ZBTB20 | 0.202<br>0.226 | Primrose syndrome | 259050 |
| ZFP142 | -0.052 | Neurodevelopmental disorder with impaired speech and hyperkinetic movements | 618425 |

### SUPPLEMENTARY INFORMATION

#### Supplementary Figure 1

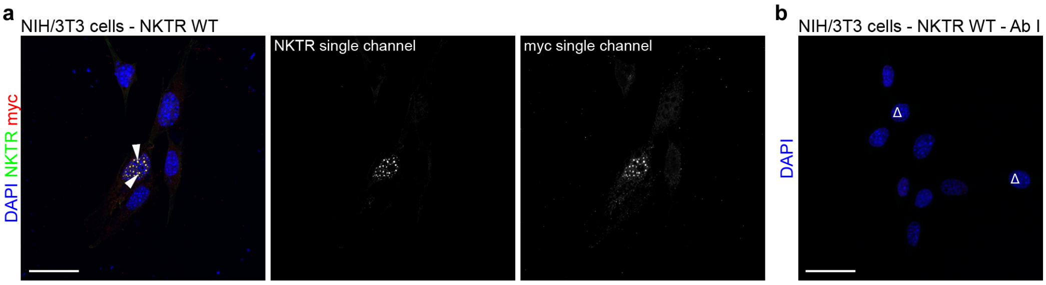


**Supplementary Fig. 1. NKTR antibody specifically recognizes murine NKTR.**
**a,b.** NIH/3T3 cells overexpressing murine myc-tagged wild type NKTR were immunolabeled for NKTR (green) and myc (red) (**a**) or incubated without primary antibodies (**b**). Single channel images are shown besides corresponding panel in (**a**). Arrowheads indicate co-expression of myc and NKTR in the nucleus; Δ indicate absence of non-specific binding of secondary antibodies. Nuclei were counterstained with DAPI.
Abbreviations: Ab I, primary antibody.
Scale bars: 30 µm.

### Supplementary Figure 2

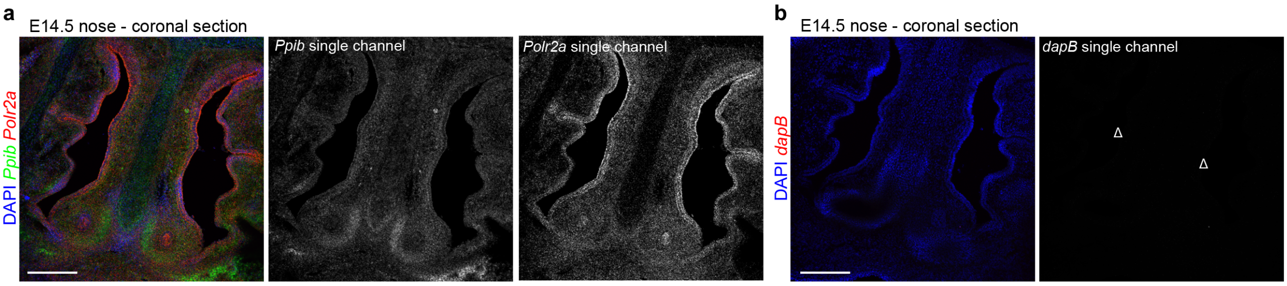


**Supplementary Fig. 2. RNAscope control probes.**

**a.** Coronal sections from wild type mouse embryo forebrain at E14.5 at the level of the nose were incubated with positive control probes against murine *Polr2a* (red) and *Ppib* (green) transcripts Single channel images are shown beside corresponding panels.

**b.** Coronal sections from wild type mouse embryo forebrain at E14.5 at the level of the nose were incubated with negative control probes against *Bacillus subtilis* dihydrodipicolinate reductase (*dapB*) transcript (red). Single channel image is shown beside corresponding panel. White Δ in indicates lack of expression of *dapB* transcript.

Sections were counterstained with DAPI.

Scale bars: 150 µm.
